# Multi-omics integration uncovers convergent gene-regulatory alterations across ubiquitin–proteasome system-associated neurodevelopmental disorders

**DOI:** 10.64898/2026.12.16.26370549

**Authors:** Marielle Oloudé, Léa Poirier, Pierre Solomon, Lise Bray, Cynthia Fourgeux, Martin Braud, Julie Mignon, Claire Chédeville, Valeria Dutan-Patiño, Stanley Boedjiono, Gaëlle Tilly, Wallid Deb, Thomas Besnard, Benjamin Cogné, Alban Ziegler, Clara Houdayer, Clément Prouteau, Anne-Marie Guerrot, François Lecoquierre, Ataf H. Sabir, Derek Lim, Lisa J. Bryson, Mark J. Hamilton, Athina Ververi, Beata S. Lipska-Ziętkiewicz, Carsten R. Lincke, Benjamin Durand, Bregje W. van Bon, Christian P. Schaaf, Cyril Mignot, Caroline Nava, Boris Keren, Célia Azevedo Soares, Damara Ortiz, Davit Babikyan, Zdeněk Sedláček, David Geneviève, Maude Grelet, Florence Riccardi, Emmanuelle Gonzales, Séverine Audebert-Bellanger, Kévin Uguen, Estelle Colin, Gwenaël Le Guyader, Henri Margot, Isabelle Maystadt, Jacques C. Giltay, Jennifer A. Bassetti, John G. Pappas, Katrin Õunap, Khaoula Zaafrane-Khachnaoui, Laurence Faivre, Sophie Nambot, Christel Thauvin-Robinet, Frédéric Tran Mau-Them, Lesley C. Ades, Lukáš Ryba, Marlène Rio, Mathilde Nizon, Nicolas Chatron, Pauline Monin, Robert Śmigiel, Sacha Weber, Suzanne G. Böhm, Sandra Mercier, Bertrand Isidor, Arnaud Droit, Frédéric Laumonnier, Nicolas Degauque, Stéphane Bézieau, Frédéric Ebstein, Sébastien Küry, Jeremie Poschmann

**Affiliations:** Nantes Université, CHU Nantes, INSERM, Center for Research in Transplantation and Translational Immunology, UMR 1064, F-44000 Nantes, France; Translational Gene Therapy Laboratory (TaRGeT), Nantes Université, CHU de Nantes, INSERM UMR 1089, Nantes, France; Nantes Université, CHU Nantes, Service de Génétique Médicale, F-44000 Nantes, France; Service de Génétique Médicale, Centre de compétence Anomalies du Développement (CLAD SOOR), CHU de Toulouse, Toulouse, France; Service de Génétique Médicale, CHU d’Angers, 4 rue Larrey, 49933 Angers Cedex 9, France; Department of Genetics and Reference Center for Developmental Disorders, CHU Rouen, F-76000 Rouen, France; Univ Rouen Normandie, Normandie Univ, Inserm U1245, FHU-G4 Génomique, F-76000 Rouen, France; West Midlands Clinical Genetics Unit, Birmingham Women’s and Children’s NHS Foundation Trust, Mindelsohn Way, Edgbaston, Birmingham B15 2TG, United Kingdom; Department of Cancer and Genomic Sciences, College of Medicine and Health, University of Birmingham, Birmingham, United Kingdom; West of Scotland Clinical Genetics Service, Queen Elizabeth University Hospital, Glasgow, United Kingdom; Department of Genetics for Rare Diseases, ‘Papageorgiou’ General Hospital, 56429 Thessaloniki, Greece; Centre for Rare Diseases, University Medical Centre, 80-952 Gdańsk, Poland; Division of Biology and Genetics, Medical University of Gdańsk, 80-211 Gdańsk, Poland; Department of Pediatrics, Erasmus MC Sophia Children’s Hospital, Erasmus University Medical Center, Rotterdam, The Netherlands; Service de Génétique Médicale, Institut de Génétique Médicale d’Alsace (IGMA), Hôpitaux Universitaires de Strasbourg, Strasbourg, France; Department of Human Genetics, Radboud University Medical Center, Nijmegen, The Netherlands; Institute of Human Genetics, Heidelberg University, Heidelberg, Germany; German Center for Mental Health (DZPG), Partner site Heidelberg/Mannheim/Ulm, Heidelberg, Germany; APHP Sorbonne Université, Département de Génétique Médicale, Hôpital Pitié-Salpêtrière et Hôpital Armand Trousseau, Paris, France; Centre de Référence Déficiences Intellectuelles de Causes Rares, Paris, France; Sorbonne Université, Paris Brain Institute-ICM, Inserm, CNRS, APHP, DMU BioGeMH, Pitié-Salpêtrière University Hospital, Paris, France; Laboratoire de Biologie Médicale Multisite SeqOIA - FMG2025, Paris, France; Medical Genetics Department, Centro de Genética Médica Doutor Jacinto Magalhães, Unidade Local de Saúde de Santo António (ULSSA), Porto, Portugal; Department of Medical Sciences, Universidade de Aveiro, Aveiro, Portugal; Division of Genetic and Genomic Medicine, Department of Pediatrics, UPMC Children’s Hospital of Pittsburgh, One Children’s Hospital Drive, 4401 Penn Avenue, Pittsburgh, PA 15224, USA; Department of Pediatrics, University of Pittsburgh School of Medicine, Pittsburgh, PA, USA; Department of Medical Genetics, Yerevan State Medical University after Mkhitar Heratsi, Yerevan, Armenia; Laboratory of Molecular Genetics, Center of Medical Genetics and Primary Health Care, Yerevan, Armenia; Department of Biology and Medical Genetics, Second Faculty of Medicine, Charles University and Motol University Hospital, V Úvalu 84, 150 06 Prague 5, Czech Republic; Université de Montpellier, Institute of Regenerative Medicine and Biotherapy (IRMB), INSERM U1183, Montpellier, France; Centre de Référence Anomalies du Développement et Syndromes Malformatifs, Service de Génétique Clinique, Hôpital Arnaud de Villeneuve, CHU de Montpellier, Montpellier, France; Service de Génétique Médicale, Centre Hospitalier Intercommunal Toulon La Seyne-sur-Mer, Hôpital Sainte-Musse, Toulon, France; CH Toulon, Centre de Compétences Maladies Rares Anomalies du Développement et Syndromes malformatifs, Toulon, France; Aix-Marseille Université, INSERM, Marseille Medical Genetics (MMG), U1251, Marseille, France; Service de Génétique Médicale et Biologie de la Reproduction, CHU de Brest, Brest, France; Univ Brest, Inserm, EFS, UMR 1078, Génétique, Génomique Fonctionnelle et Biotechnologies (GGB), Brest, France; Univ Angers, CHU Angers, Inserm, CNRS, MITOVASC, SFR ICAT, F-49000 Angers, France; Service de Génétique, CHU de Poitiers, 2 rue de la Milétrie, 86000 Poitiers, France; Genetic Medicine Division, Diagnostics Department, University Hospitals of Geneva, Geneva, Switzerland; Reference Center for Rare Disease “Neurogenetics”, Department of Medical Genetics, Bordeaux University Hospital (CHU Bordeaux), Bordeaux, France; Medical Genetics Department, University Hospital of Bordeaux, Bordeaux, France; Centre de Génétique Humaine, Institut de Pathologie et de Génétique (IPG), Gosselies, Belgium; URPHyM, Faculté de Médecine, Université de Namur, Namur, Belgium; Department of Genetics, Wilhelmina Children’s Hospital, University Medical Center Utrecht, Utrecht University, PO Box 85090, 3508 AB Utrecht, The Netherlands; Division of Medical Genetics, Department of Pediatrics, Weill Cornell Medicine, New York, NY, USA; Clinical Genetic Services, Department of Pediatrics, NYU Grossman School of Medicine, NYU Langone Health, New York, NY 10016, USA; Clinical Genetics, NYU Orthopedic Hospital, New York, NY 10010, USA; Genetics and Personalized Medicine Clinic, Tartu University Hospital, 50406 Tartu, Estonia; Department of Genetics and Personalized Medicine, Institute of Clinical Medicine, University of Tartu, 50406 Tartu, Estonia; Service de Génétique Médicale, Hôpital L’Archet 2, CHU de Nice, Nice, France; Université Côte d’Azur, Inserm U1081, CNRS UMR 7284, IRCAN, Nice, France; Centre de Génétique et Centre de Référence Anomalies du Développement et Syndromes Malformatifs, FHU-TRANSLAD, CHU Dijon Bourgogne, Dijon, France; Université Bourgogne Europe, Inserm UMR 1231, Centre de recherche Translationnelle en Médecine moléculaire (CTM), équipe GAD, Dijon, France; Laboratoire de Génomique Médicale, Unité Fonctionnelle Innovation en Diagnostic Génomique des Maladies Rares, FHU-TRANSLAD, CHU Dijon Bourgogne, Dijon, France; Department of Clinical Genetics, The Children’s Hospital at Westmead, Sydney Children’s Hospitals Network, Westmead, NSW, Australia; Service de Médecine Génomique des Maladies Rares, Hôpital Necker-Enfants Malades, AP-HP, 75015 Paris, France; Université Paris Cité, INSERM UMR 1163, Institut Imagine, Developmental Brain Disorders Laboratory, Paris, France; Service de Génétique, Laboratoire de Cytogénétique, Groupement Hospitalier Est, Hospices Civils de Lyon, Bron, France; Institut NeuroMyoGène, Pathophysiology and Genetics of Neuron and Muscle, Université Claude Bernard Lyon 1, CNRS UMR 5261, INSERM U1315, Lyon, France; Service de Génétique, Hôpital Femme Mère Enfant, Hospices Civils de Lyon, Bron, France; Department of Pediatrics, Endocrinology, Diabetology and Metabolic Diseases, Wroclaw Medical University, 50-368 Wrocław, Poland; Division Laboratories, Pharmacy and Biomedical Genetics, University Medical Center Utrecht, PO Box 85090, 3508 Utrecht, the Netherlands; Department of Molecular Medicine, Faculty of Medicine, Université Laval, and Centre de recherche du CHU de Québec - Université Laval, Québec, Canada; Université de Tours, INSERM, Imaging Brain and Neuropsychiatry iBraiN U1253, 37032 Tours, France; Service de Génétique, CHU de Tours, 37044 Tours, France

**Keywords:** ubiquitin-proteasome system, neurodevelopmental disorders, multi-omics integration, E2F, mature microRNA, radial glia, PAX6, T lymphocytes

## Abstract

Variants affecting distinct components of the ubiquitin–proteasome system (UPS) cause neurodevelopmental disorders with overlapping clinical features, but whether these disorders share common molecular alterations remains unclear. Here, we investigated a cohort of individuals carrying variants in nine UPS genes encoding proteasome subunits, E3 ubiquitin ligases and deubiquitinases. Integrative transcriptomic, microRNA and epigenomic profiling of expanded T lymphocytes identified a molecular signature associated with clinical status and enriched in genes involved in cell-cycle regulation and biosynthetic processes. Reduced expression of this gene programme was confirmed in a second cohort, with decreased E2F target expression observed across the three functional classes of UPS disorders. In the discovery cohort, these transcriptional alterations were accompanied by reduced promoter H3K27 acetylation and changes in microRNA expression, implicating multiple layers of gene regulation. Analysis of the developing brain revealed prominent expression of the identified gene programme in early neural progenitor populations. Isogenic neural models also exhibited alterations in cell-cycle-associated transcription, although their direction differed from that observed in T lymphocytes in selected cerebral organoid models. Together, our findings identify reduced E2F-associated transcription as a shared molecular feature of genetically distinct UPS disorders and suggest that context-dependent dysregulation of cell-cycle-associated gene programmes may contribute to their overlapping neurodevelopmental phenotypes.

## Introduction

Trio-based sequencing studies have identified hundreds of genes in which variants cause intellectual disability, developmental delay, autism or epilepsy [1, 2].This highlights the considerable heterogeneity amongst neurodevelopmental disorders (NDDs), which contrasts with the strong similarities in clinical presentation often observed in individuals with different genetic diagnoses. One hypothesis to explain these phenotypic similarities is that they are underpinned by common molecular changes in the cells of patients with distinct genetic alterations. These molecular changes are thought to be constitutive and not limited to neuronal cells. Studies on DNA methylation in blood have shown that several Mendelian neurodevelopmental disorders (NDDs) share a methylation profile in peripheral blood, despite the predominance of their neurological manifestations [3, 4]. This molecular convergence is likely prominent in particular within the group of NDDs associated with dysfunction of the ubiquitin-proteasome system (UPS-NDDs).

The ubiquitin-proteasome system (UPS), encoded by more than 900 human genes, comprising ∼40 E2s, ∼670 E3 ligases [5], ∼100 deubiquitinases [6] and ∼50 proteasome subunits, regulators and assembly chaperones, is the main pathway for protein degradation in eukaryotic cells. Its activity can be disrupted by variants arising at various stages of the cellular process, whether in the genes encoding the E1, E2 and E3 enzymes that attach ubiquitin chains to substrates, the deubiquitinases (DUBs) that remove them, or the 26S proteasome that degrades ubiquitin-tagged proteins. Within the proteasome, variants can affect the subunits of the 19S regulatory particle, which contains an ATPase base and a non-ATPase lid, or the subunits of the 20S catalytic particle [6–9]. By controlling when cyclins, CDK inhibitors, transcription factors and chromatin regulators are degraded, the UPS helps to coordinate cell division, biosynthesis and changes in cellular state [10, 11]. In neural progenitors, for example, proteasomal regulation of the turnover of components of the REST and Notch signaling pathways helps to determine whether cells continue to proliferate or differentiate [12, 13]. Furthermore, proteasome activity also changes as cells exit the pluripotent state [14].

Strikingly, a large number of the variants that disrupt the different UPS-mediated protein degradation processes result in a neurodevelopmental phenotype, in other words, a UPS-NDD. We have contributed to defining a subgroup of UPS-NDDs caused by variants in proteasome genes, the neurodevelopmental proteasomopathies. These include disorders associated with heterozygous variants in genes encoding lid subunits of the 19S regulatory particle, such as Stankiewicz-Isidor syndrome (MIM: 617516; *PSMD12*) [15] and the *PSMD11*-related NDD [16]; disorders associated with heterozygous variants in genes encoding base ATPase subunits, namely Ebstein-Bézieau neurodevelopmental syndrome (MIM: 621539; *PSMC3*) and Yu-Küry neurodevelopmental syndrome (MIM: 621565; *PSMC5*) [17, 18], and a syndrome of microcephaly and intellectual disability caused by biallelic variants in *PSMB1*, which encodes the β6 subunit of the 20S core particle (MIM: 620038) [19]. Beyond the proteasome, UPS-NDDs also arise from variants in genes encoding E3 ligase components and DUBs. Among cullin-RING ligases, *CUL4B* variants cause the X-linked intellectual developmental syndromic disorder of Cabezas type (MIM: 300354) [20, 21], and *CUL3* loss-of-function variants cause a syndromic NDD [22]. Variants in the DUB genes *USP7* and *BAP1* cause Hao-Fountain syndrome and Küry-Isidor syndrome, respectively, two NDDs both characterized by speech delay and behavioral abnormalities [23–25]. Most of these disorders have been characterized gene by gene, usually in less then a dozen people and using functional tests specific to that gene.

Our previous studies had uncovered two types of alterations that may be common to cells derived from patients with different UPS-NDDs. First, immune cells from individuals with variants in all proteasome genes tested show proteotoxic stress and type I interferon (IFN)-associated response [15–18]. Related findings in recessive proteasome-associated autoinflammatory syndromes [26–30] suggested that immune dysregulation might extend to other UPS-associated NDDs [31]. Second, some of the proteins involved act on chromatin, such as BAP1, which, as the catalytic subunit of the Polycomb repressive deubiquitinase complex, removes H2AK119 monoubiquitin [32]. We previously found altered gene regulatory mecanisms (H3K27ac state) in PBMCs from individuals with *BAP1*-related NDD variants [25]. In addition, H2AK119ub and H3K27me3 both mark Polycomb-repressed chromatin [33], which raises the possibility that variants in UPS genes affect transcription through chromatin as well as through protein turnover. Our work on *PSMC5* also linked variant-specific proteasome defects to altered neural progenitor differentiation and neuronal phenotypes [18]. Independent work also linked PSMC5 insufficiency and the P320R variant to impaired proteasome function [34].

Assuming that pathophysiological mechanisms shared by UPS-NDDs would involve more than one molecular layer, several levels of regulation need to be profiled in the same T-cell samples. Thus, chromatin accessibility and histone modifications provide context for changes in transcription, while mature miRNAs offer a readout of post-transcriptional regulation. Some miRNAs participate in feedback circuits with MYC and E2F [35–37]. Given that it can be difficult to detect coordinated variations between these different measures in analyses focusing on individual genes [38], a multi-layer integration must be performed to identify patterns of variation that are shared across layers but too weak to be detected gene by gene [39, 40].

Here we describe a cohort of 42 affected individuals with variants in nine UPS genes, together with unaffected relatives. Eighteen of these individuals have been described previously; the remaining 24, including all individuals with *PSMC2*, *PSMD6*, *PSMD12*, *CUL3* and *CUL4B* variants in this cohort, are provisionally classified as newly reported, pending confirmation for six of them. Detailed clinical and genetic descriptions of the *PSMC2*, *PSMD6* and *CUL4B* series are being prepared separately; here we summarize the clinical and genetic findings needed to interpret the molecular analyses. We integrated six molecular layers in T lymphocytes from individuals with variants in five UPS genes and from unaffected relatives, and we tested the resulting frozen signature in an independent validation series that extended the genetic scope to seven genes across the three UPS classes. We examined the regulatory architecture of the shared molecular program through chromatin and directly measured mature miRNAs, located it in normal fetal brain development [41, 42], and studied its expression in isogenic neural progenitors and cerebral organoids [43, 44]. Finally, case-level functional assays in T cells and targeted RT-qPCR in PSMC5 R325W neural progenitors explored the cellular contexts in which the program is expressed.

## Results

### Clinical and genetic features of 42 participants with variants in nine primary UPS genes

The BioTND-UPS biocollection, which gathers blood samples and clinical data from individuals with UPS-NDDs and their relatives at Nantes University Hospital (Methods), provided samples from 95 participants. We grouped 42 participants by their primary UPS variant and included 53 unaffected comparison participants, most of them parents. The nine primary genes represent three UPS functions (Fig. 1A). CUL3 and *CUL4B* encode cullin-RING E3 ligase scaffolds, and USP7 and BAP1 encode deubiquitinases. The other five genes encode subunits of the 19S proteasome regulatory particle: PSMD6 and PSMD12 in the lid and the ATPases PSMC2, *PSMC3* and PSMC5 in the base. The 42 include an adult *PSMC3* variant carrier without an NDD diagnosis and a *CUL4B* participant whose recorded sex differed from that inferred from RNA. We retained both in the genetic description and excluded them from validation (Methods).

**Figure 1.**
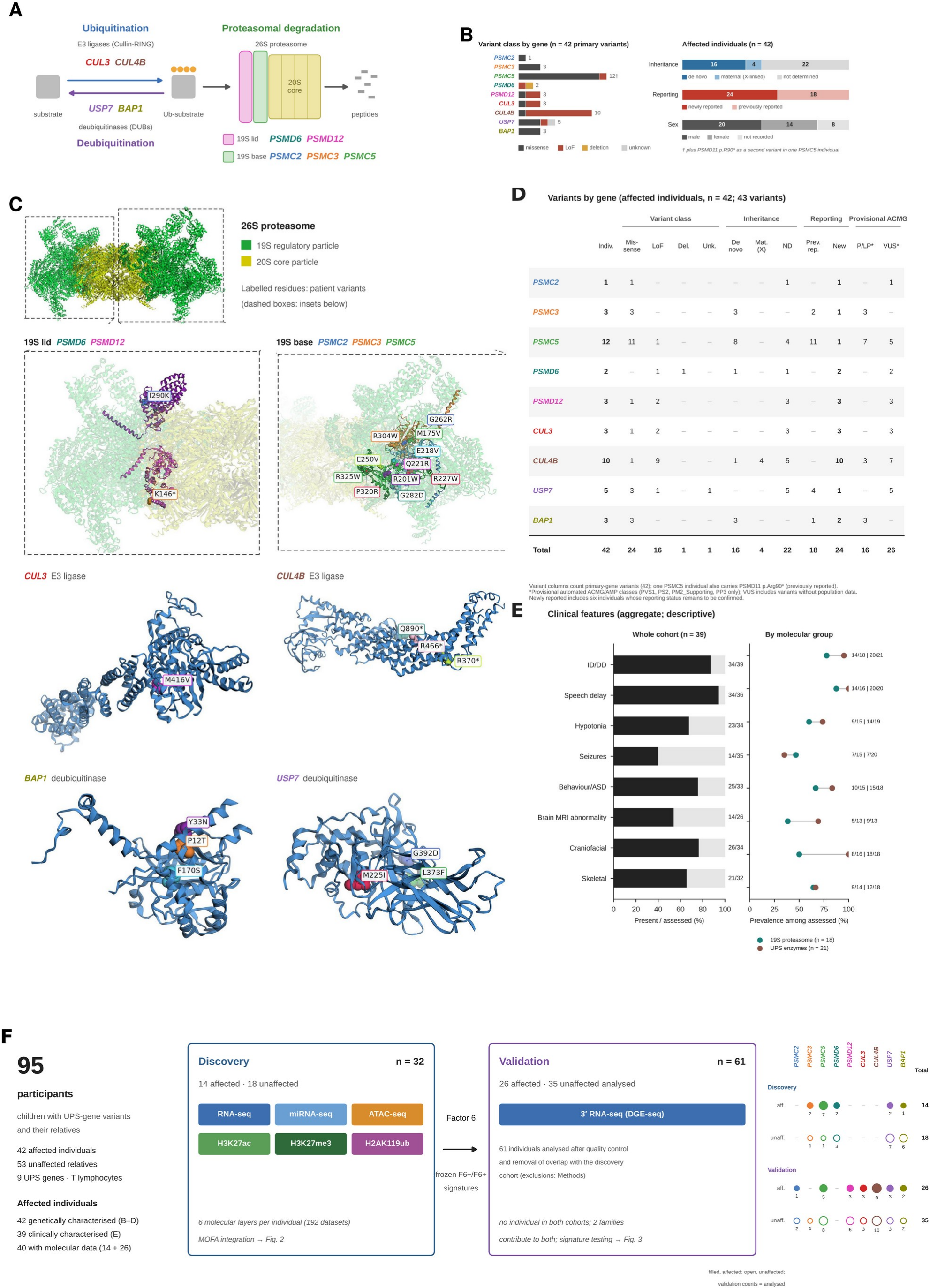
Genetic, structural and clinical features of the UPS-NDD cohort and study design. (A) The nine primary genes affected in the cohort encode cullin-RING E3 ligase scaffolds (*CUL3*, *CUL4B*), deubiquitinases (*USP7*, *BAP1*) or subunits of the 19S regulatory particle of the 26S proteasome. The latter comprise lid subunits (*PSMD6*, *PSMD12*) and base ATPases (*PSMC2*, *PSMC3*, *PSMC5*). Colours identify genes throughout. (B) Left, primary variants in 42 individuals, grouped by gene and variant class (missense, loss of function [nonsense, frameshift or splice] or copy-number deletion). The dagger marks the individual with a *PSMC5* variant who also carries *PSMD11* p.Arg90*. Right, inheritance, provisional reporting status and sex. The group includes an adult *PSMC3* carrier without an NDD and a *CUL4B* participant whose recorded sex differed from that inferred from RNA (Methods). (C) Variant positions on structures of the 26S proteasome, *CUL3*, *CUL4B*, *BAP1* and *USP7*. Dashed boxes on the proteasome mark the 19S lid and base, enlarged below. (D) Aggregate summary by gene of the 42 affected individuals (43 variant observations): number of individuals; variant class (missense, loss of function, deletion, unknown); inheritance (de novo, maternal X-linked, not determined); reporting status (previously reported, newly reported); and provisional ACMG/AMP class (P/LP* or VUS*). The 24 newly reported individuals are provisional, because the reporting status of six remains to be confirmed. Classifications use only PVS1, PS2, PM2_Supporting and PP3 (Methods). P/LP*, provisionally pathogenic or likely pathogenic. VUS*, variant of uncertain significance, including variants for which population frequency could not be assessed. Parental sampling yielded 10 trios and 21 duos; the remaining 11 individuals were sampled alone. (E) Clinical features of 39 individuals (aggregate, descriptive). Left, whole cohort: proportion of assessed individuals with each feature, with present/assessed counts. Right, prevalence among assessed individuals by molecular group (19S proteasome, n = 18; UPS enzymes, n = 21), with present/assessed counts for each group. Denominators include only individuals assessed for the feature. Group comparisons are descriptive. ID/DD, intellectual disability or developmental delay. ASD, autism spectrum disorder. (F) Study design: Of 95 participants, 42 were classified as affected and 53 as unaffected. Discovery included 14 affected and 18 unaffected participants. RNA-seq, miRNA-seq, ATAC-seq and ChIP-seq for H3K27ac, H3K27me3 and H2AK119ub yielded 192 datasets for MOFA integration (Fig. 2). After quality control and exclusions, the 3′ RNA-seq validation series included 26 affected and 35 unaffected participants (Methods). The two series had no individuals in common, although two families contributed members to both. Right, participant counts by gene and cohort (filled, affected; open, unaffected).

Eighteen participants appeared in earlier reports of *PSMC3*, *PSMC5*, *USP7* or *BAP1* disorders [17, 18, 24, 25]. We provisionally classified the other 24 as newly reported. They include all participants with variants in *PSMC2* (one), *PSMD6* (two), *PSMD12* (three), *CUL3* (three) and *CUL4B* (ten), one each with variants in *PSMC3*, *PSMC5* and *USP7*, and two with variants in *BAP1*. The referring centres are confirming prior reporting for the six participants with *PSMD12* or *CUL3* variants. Several participants carry recurrent variants, so the count of provisionally newly reported individuals exceeds the count of distinct new variants. Detailed clinical and genetic descriptions of the *PSMD6* and *CUL4B* series are in preparation.

Across the 42 participants, we recorded 43 variant observations (Fig. 1B,D). One participant with *PSMC5* p.Gln221Arg also carried a paternally inherited truncating variant in *PSMD11* (p.Arg90*). *PSMC5* (12 participants) and *CUL4B* (10) were the largest groups. Missense variants predominated, especially in the proteasome base. Nonsense, frameshift and splice variants were frequent in *CUL4B*, *PSMD12* and *CUL3*, and one participant had a whole-gene *PSMD6* deletion. The primary variant arose de novo in 16 individuals, and four *CUL4B* participants carried maternally inherited X-linked variants. Inheritance was not determined for 22 participants, usually because parental samples were unavailable. Sampling yielded 10 trios, 21 duos and 11 probands without a parental sample. Fig. 1D summarises provisional automated ACMG/AMP classes (16 provisionally pathogenic or likely pathogenic and 26 of uncertain significance), based on population frequency, de novo status, null-variant and in silico evidence including CADD scores (Methods); clinical curation of these classifications is pending.

Mapped onto three-dimensional structures, proteasome variants occurred in both the 19S ATPase ring and the lid (Fig. 1C). PSMC5 p.Arg201Trp, p.Pro320Arg and p.Arg325Trp and PSMC3 p.Arg304Trp all located to the ATPase ring. Variants in CUL3, CUL4B, BAP1 and USP7 spanned scaffold and catalytic domains, with nonsense and frameshift variants distributed along the scaffold. The cohort therefore samples structurally diverse perturbations of proteasome subunits, cullin-RING scaffolds and deubiquitinases.

Among the 39 clinically characterized individuals, 34/39 (87%) had intellectual disability or global developmental delay, and 34/36 assessed for speech delay (94%) had this feature (Fig. 1E). Behavioral features or autism spectrum disorder were reported in 25/33 (76%), craniofacial features in 26/34 (76%), hypotonia in 23/34 (68%) and skeletal anomalies in 21/32 (66%). Fourteen of 35 (40%) had seizures, and 14/26 (54%) had an abnormal brain MRI. Among those assessed in the 19S proteasome group (n = 18) and the UPS enzyme group (n = 21), respectively, intellectual disability or developmental delay was present in 14/18 and 20/21, and speech delay in 14/16 and 20/20. Craniofacial features were recorded in 8/16 and 18/18. These descriptive comparisons, made on assessed-only denominators, show that genetically distinct perturbations of the proteasome and of UPS enzymes converge on an overlapping core of intellectual disability and speech delay, which motivated a search for shared molecular alterations.

The molecular analyses were organised in two stages (Fig. 1F). The discovery cohort comprised 14 affected and 18 unaffected individuals, each profiled for six molecular layers in expanded T lymphocytes. An independent validation series of 26 affected and 35 unaffected individuals was profiled by 3′ RNA sequencing after quality control and removal of individuals already included in discovery (Methods). No individual contributed to both cohorts, although two families had members in each cohort. Sixteen of the 26 affected individuals in validation carried variants in four genes absent from discovery (*PSMC2*, *PSMD12*, *CUL3* and *CUL4B*).

### Unsupervised six-layer integration identifies a disease-associated factor

To look for molecular variation shared across affected individuals without imposing a genetic grouping, we integrated mRNA, mature miRNA, ATAC-seq, H3K27ac, H3K27me3 and H2AK119ub measurements from the 32 discovery individuals using multi omics factor analysis (MOFA) [39]. We performed variance-stabilising normalisation and selection of the 5,000 most variable features per layer except mature miRNA, for which we retained all 579 detected features (Methods, Fig. 2A). Most factors were dominated by a single layer: Factor 1 explained 44.2% of RNA variance and Factor 3 35.7% of ATAC variance, and Factors 1, 2, 3 and 7 correlated with the number of detected features, which suggests global technical differences between samples. Clinical status was not used to fit the latent factors; associations with status were tested after integration.

**Figure 2.**
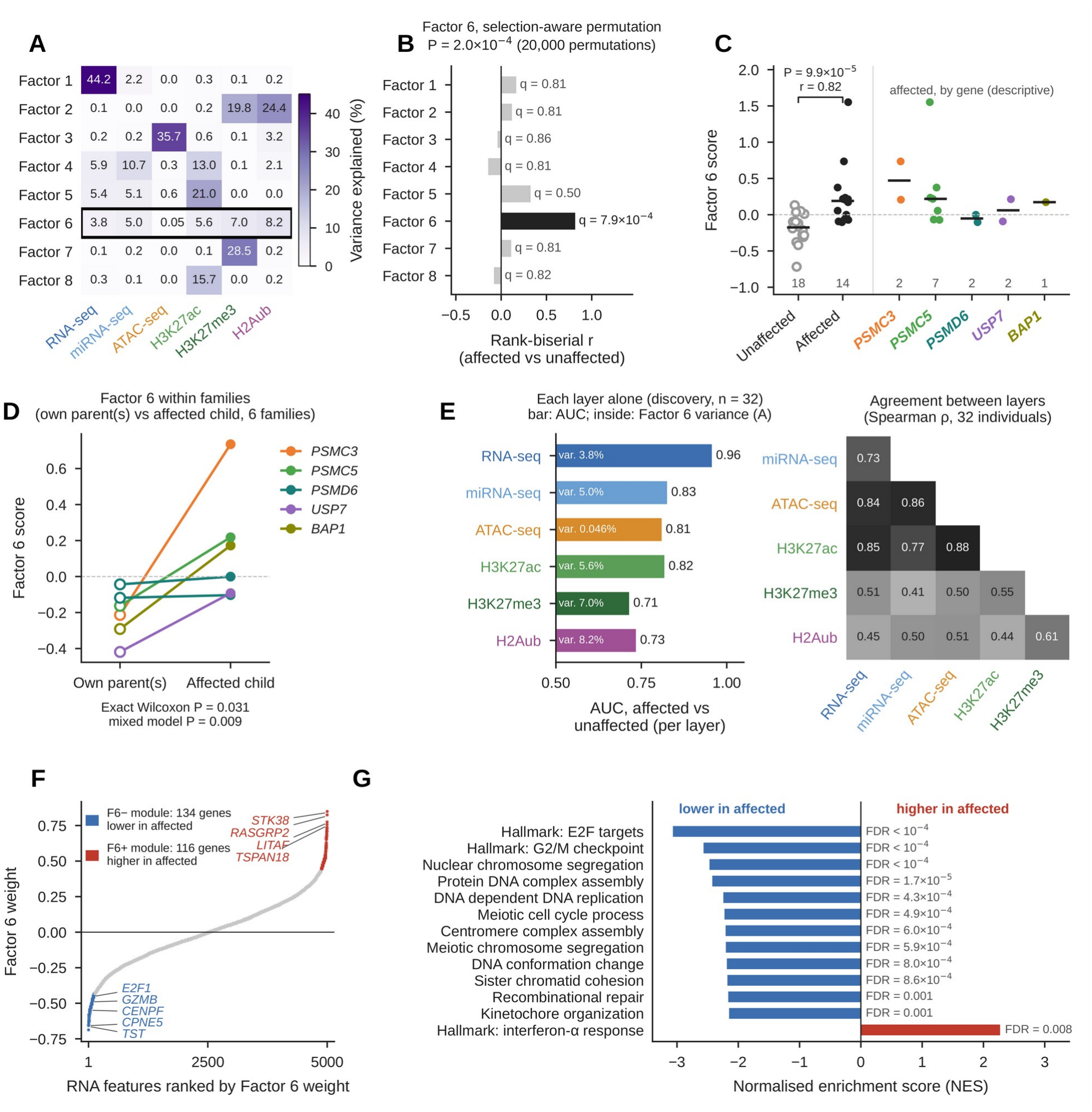
Unsupervised six-layer integration identifies Factor 6. Discovery cohort, 14 affected and 18 unaffected individuals; cultured T lymphocytes. (A) Percentage of variance explained by each of the eight MOFA factors in each layer. (B) Association of each factor with clinical status (rank-biserial correlation; Mann–Whitney test with Benjamini–Hochberg [BH] q values across eight factors). The panel title gives the selection-aware P value: the minimum P across factors compared with its distribution under 20,000 unrestricted label permutations, assuming exchangeability of individuals. (C) Factor 6 scores by status (left) and by affected gene (right); bars, medians. (D) Factor 6 scores in the six families with an affected child and at least one profiled parent. Each line connects the parental mean to the child’s score (exact signed-rank P = 0.031, family random-intercept P = 0.009). (E) Left, area under the curve (AUC) for distinguishing clinical status using each layer’s in-sample Factor 6 projection (centred data × Factor 6 weights). Numbers in the bars give the percentage of variance explained in A. Right, Spearman correlations between layer projections. All projections derive from the jointly fitted model. H2Aub, H2AK119ub. (F) RNA features ranked by Factor 6 weight. The 134 genes with the most negative weights (F6−) and the 116 with the most positive weights (F6+), the top 5% of absolute weights, define the fixed signatures; given the orientation of Factor 6, F6− genes are expected to be lower and F6+ genes higher in affected individuals. Principal-component analysis of the 5,000 RNA features and of the 250 signature genes is shown in Supplementary Fig. S13. (G) Preranked GSEA using all Factor 6 RNA weights (gseapy, 10,000 permutations). At FDR < 0.05, 12 gene sets were enriched at the negative end and the Hallmark IFN-α response at the positive end. FDR estimates returned as zero are shown as < 10⁻⁴, the resolution of 10,000 permutations. NES, normalised enrichment score.

Only Factor 6 was associated with clinical status (Fig. 2B,C). Oriented so that scores were higher in affected individuals, it separated the groups with a rank-biserial correlation of 0.82 (nominal Mann–Whitney P = 9.9 × 10⁻⁵; Benjamini–Hochberg q = 7.9 × 10⁻⁴ across eight factors). Because Factor 6 was singled out by its association with status, we evaluated the whole select-then-test procedure by recomputing the minimum P across the eight factors after random label permutation; an association as strong as the observed one arose in 3 of 20,000 permutations (selection-aware P = 2.0 × 10⁻⁴; Fig. 2B). Factor 6 scores were higher in affected individuals with variants in each of the five discovery genes, most clearly for *PSMC5* and *PSMC3* (Fig. 2C). In all six families in which an affected child and at least one parent were profiled, the affected child had a higher Factor 6 score than the parental mean (exact signed-rank P = 0.031; family random-intercept model P = 0.009; Fig. 2D). Because affected children were compared with adult relatives, this within-family comparison does not separate disease status from generation (Limitations).

Factor 6 explained a modest but distributed fraction of variance in five of the six layers—3.8% of RNA, 5.0% of mature miRNA, 5.6% of H3K27ac, 7.0% of H3K27me3 and 8.2% of H2AK119ub—and about 0.05% of ATAC variance (Fig. 2A,E). When each layer’s centred data were projected onto its Factor 6 weights, the projected scores separated affected from unaffected individuals in every layer, with in-sample areas under the curve (AUC) from 0.71 (H3K27me3) to 0.96 (RNA), and 0.81 for ATAC (Fig. 2E). The small ATAC component captured by Factor 6 is therefore aligned with clinical status, although most ATAC variance belongs to other factors. Factor 6 projections, which derive from one jointly fitted model, reveal coordinated molecular variation across multiple regulatory layers, and the layer scores were correlated with one another (Fig. 2E, right).

We next defined the molecular content of Factor 6 through the RNA layer, whose features map directly to genes. The genes in the top 5% of absolute Factor 6 RNA weights defined a frozen signature of 134 negatively weighted genes (F6−) and 116 positively weighted genes (F6+), fixed at this stage (Fig. 2F). Because Factor 6 is oriented to be higher in affected individuals, F6− genes are expected to be lower and F6+ genes higher in affected individuals; genes were selected by their weights, not by individual differential-expression tests. The signature concentrated the case–control difference: the first principal component of the 5,000 most variable genes (44.4% of variance) did not separate the groups (two-sided exact Wilcoxon rank-sum P = 0.49; Supplementary Fig. S13), whereas the first principal component of the 250 signature genes (34.6% of variance) did (P = 4.7 × 10⁻⁵). Because these genes were selected through a status-associated factor, this comparison characterises the discovery cohort, and the signature is tested independently in Fig. 3. Preranked enrichment on the full Factor 6 weight vector showed that the negative side was dominated by cell-cycle programmes, including Hallmark E2F targets and G2/M checkpoint genes, nuclear chromosome segregation, spindle organisation and DNA replication and repair (12 negatively enriched sets at FDR < 0.05), whereas the positive side was enriched for Hallmark IFN-α response genes (Fig. 2G). Protein-interaction analysis of F6− genes identified modules for the spindle-assembly checkpoint and microtubule organisation, kinetochore assembly, and DNA replication and repair, with smaller modules for ERK/MAPK–semaphorin–plexin signalling and natural killer cell-mediated immunity; together with annotation-based groupings, these define the functional components analysed in Fig. 3F. Factor 6 therefore contrasts a proliferative, cell-cycle-coupled programme that is lower in affected T cells with a defence- and interferon-associated programme that is higher.

**Figure 3.**
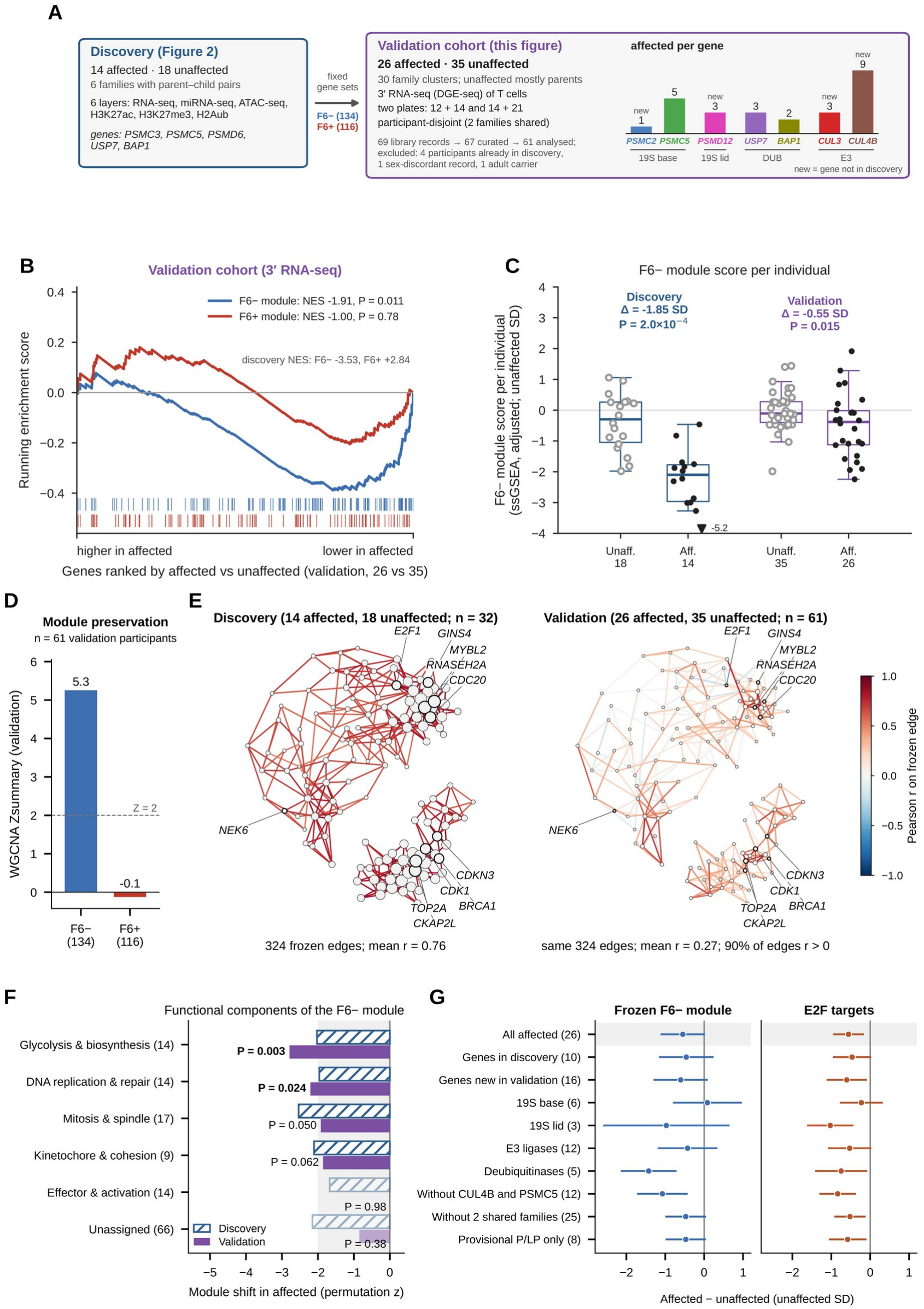
The frozen F6− signature is reproduced in an independent validation series. (A) Discovery and validation designs. Validation: 26 affected and 35 unaffected individuals profiled by 3′ RNA-seq of T cells on two plates; 30 family clusters used in inference; no individual was profiled in both cohorts, and two families have members in both. Right, affected individuals per gene in validation; “new”, gene not represented in discovery. (B) Running enrichment scores of the frozen F6− and F6+ sets in the validation series, from preranked GSEA on the covariate-adjusted affected-versus-unaffected statistic; NES and nominal P for validation are given in the key, and the discovery NES is shown for comparison. (C) Individual adjusted F6− ssGSEA scores in discovery and validation; trimmed-mean differences in unaffected SD units with label-permutation P values. One discovery affected value (−5.15) lies below the axis range and is drawn at the lower axis limit (▾, labelled −5.2); it is included in all statistics. (D) WGCNA module preservation (Zsummary) of F6− and F6+ in the 61 validation participants, with discovery as the reference (signed network, 200 permutations); dashed line, Zsummary = 2. (E) Co-expression networks of the 134 frozen F6− genes in discovery (left; n = 32) and validation (right; n = 61). Node positions and the 324 edges connecting each gene to its three strongest discovery partners were fixed across cohorts. Node area represents cohort-specific intramodular connectivity on a common scale, and edge colour represents Pearson correlations of adjusted expression residuals (residuals of clinical status in discovery, and of cohort plate and clinical status in validation). Labelled genes were selected exclusively from the discovery cohort. Additional network-preservation analyses are provided in Supplementary Fig. S14 and Supplementary Table S10. (F) Validation shifts of the F6− functional components after composition adjustment (z relative to a label-permutation null; hatched, discovery; filled, validation; P, validation permutation P; faded, P > 0.3); numbers in parentheses, genes per component. (G) Genetic breadth: affected–unaffected differences in validation for the frozen F6− module (blue) and Hallmark E2F targets (orange) for all affected participants, previously and newly represented genes, the four molecular subgroups, exclusion of *CUL4B* and *PSMC5* together, exclusion of the two families with members in both cohorts, and provisional P/LP variants only. Points, estimates in unaffected SD units; bars, approximate 95% family-cluster intervals; parentheses, number of affected participants, each compared with the same 35 unaffected participants. Subgroup estimates are exploratory; leave-one-gene-out and leave-one-family-out results are in Supplementary Table S3.

### F6− signature is reproduced in an independent validation series

We tested the fixed F6− and F6+ gene sets in the validation series (Fig. 3A). Both cohorts were profiled by 3′ RNA sequencing, with separate batches for library preparation and sequencing. In validation, F6− was negatively enriched among genes ranked by the covariate-adjusted affected-versus-unaffected statistic (NES −1.91; nominal P = 0.011), in the same direction as in discovery (NES −3.53; Fig. 3B; Supplementary Fig. S1). The F6+ signature was not reproduced (NES −1.00, P = 0.78).

At the level of individuals, adjusted F6− scores were lower in affected participants, with a trimmed-mean difference of −0.55 unaffected SD (label-permutation P = 0.015; discovery −1.85 SD, P = 2.0 × 10⁻⁴; Fig. 3C). A family-cluster regression on the same scores gave −0.55 SD with an approximate 95% confidence interval (CI) of −1.12 to +0.02, so the shift was of the same size when relatedness was taken into account, with an interval that reached zero.

We then asked whether F6− genes also retained their co-expression organisation in validation, a property distinct from the mean shift of the programme. In WGCNA module-preservation analysis with discovery as the reference network and the same 61 validation participants, F6− had a Zsummary of 5.3, in the range conventionally interpreted as moderate preservation (2–10), whereas F6+ showed no preservation (Zsummary −0.1; Fig. 3D). F6− preservation was carried mainly by the connectivity component (Zconnectivity 9.0), which reflects conservation of the pattern of gene–gene correlations, rather than by the density component (Zdensity 1.5), which reflects their strength. The networks illustrate this pattern (Fig. 3E). In discovery, the 134 F6− genes were densely connected (324 frozen edges linking each gene to its three strongest discovery partners; mean Pearson r = 0.76). Drawn with the same edges and node positions from covariate-adjusted residuals of the validation participants, 89.5% of these edges remained positively correlated, with weaker correlations (mean r = 0.27). Across the whole module, the correspondence between discovery and validation gene–gene correlations exceeded that of random modules matched for size, expression features and discovery edge strength, whereas the ranking of intramodular connectivity was not preserved beyond strength-matched random modules (Supplementary Fig. S14 and Supplementary Table S10).

The validation cohort therefore reproduces the transcriptional shift of the frozen F6− programme and retains part of its co-expression organisation: the positive correlation structure of F6− persists, with weaker coupling than in discovery, whereas F6+ is neither shifted nor co-expressed as in discovery.

To see which parts of F6− were reproduced, we divided it into functional components defined from its protein-interaction and annotation structure (Fig. 3F). After adjustment for composition, the glycolysis/biosynthesis (z = −2.79, permutation P = 0.0035) and DNA replication/repair components (z = −2.21, P = 0.024) showed the clearest shifts, the mitosis/spindle (z = −1.92, P = 0.050) and kinetochore/cohesion components (z = −1.86, P = 0.062) shifted in the same direction, and the effector/activation component did not shift (z = −0.02). The most reproducible part of the signature therefore links DNA replication to biosynthetic metabolism, two processes that are coordinated during cell growth and division.

We next examined whether the reduction in F6− extended across different UPS genes (Fig. 3G). Similar reductions were observed in affected participants with variants in genes included in the discovery cohort (−0.46 SD, approximate 95% CI −1.16 to +0.24, n = 10) and in newly represented genes (−0.60 SD, −1.30 to +0.09, n = 16). Estimates differed between the four molecular subgroups: F6− was clearly lower in the five DUB-associated participants (−1.42 SD; −2.14 to −0.71), negative but imprecise in the E3 (−0.43 SD; n = 12) and 19S lid groups (−0.97 SD; n = 3), and close to zero in the six 19S base participants (+0.08 SD). Hallmark E2F targets, a broader cell-cycle readout that overlaps F6−, had negative point estimates in all four subgroups and in both previously and newly represented genes (−0.46 and −0.60 SD). F6− estimates ranged from −0.76 to −0.41 SD when each gene was left out in turn; after excluding the two largest affected groups (*PSMC5* and *CUL4B*) together, the remaining 12 affected participants had estimates of −1.07 SD for F6− and −0.83 SD for E2F targets. Excluding the two families represented in both cohorts gave −0.47 SD for F6− (−1.00 to +0.05) and −0.52 SD for E2F targets (−0.92 to −0.12), and restricting the analysis to provisionally pathogenic or likely pathogenic variants gave comparable estimates (Fig. 3G; Supplementary Fig. S4 and Supplementary Table S3).

The direction of the F6− reduction therefore holds across a genetically broader series, its size varies between UPS subgroups, and E2F-associated transcription is the most consistently shared component.

### Shared E2F-associated programmes are accompanied by promoter H3K27ac changes and gene-specific responses

The replication analyses pointed to E2F-associated transcription as the element shared most widely across UPS classes. We therefore examined this programme directly, together with inferred transcription factor-associated activity, chromatin and gene-specific UPS responses (Fig. 4). Hallmark E2F target expression was lower in affected individuals in discovery (−0.71 unaffected SD; permutation P = 0.014) and in validation (−0.56 SD; P = 0.005), with negative estimates for most individual genes (Fig. 4A). Grouping validation participants into the three broader UPS functional classes, E2F targets were lower in proteasome-associated (−0.49 SD), DUB-associated (−0.75 SD) and E3-associated participants (−0.53 SD; P = 0.044), and related programmes—DREAM target genes, MYC targets and mTORC1 signalling (−0.54 SD; P = 0.022)—moved in the same direction (Fig. 4B). In contrast, the complete F6− module, examined in the four molecular subgroups, was clearly lower in the 19S lid and DUB subgroups but not in the 19S base or E3 subgroups (Fig. 4C). The most broadly shared alteration is therefore E2F-associated transcription rather than the complete discovery signature.

**Figure 4.**
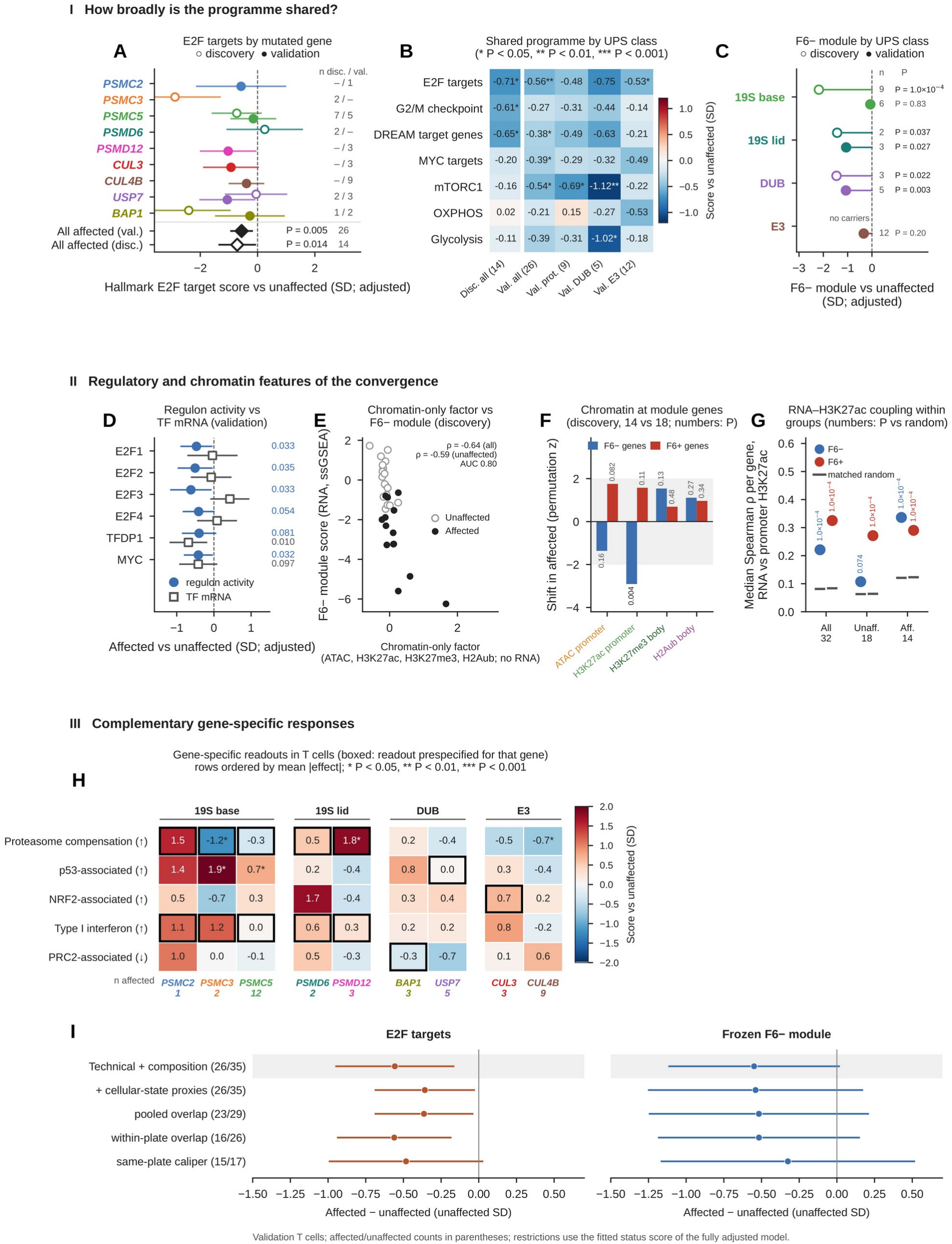
E2F-associated programmes, regulatory features and cellular-state sensitivity. (A) Hallmark E2F target scores by affected gene in discovery (open) and validation (filled) (unaffected SD units, OLS with plate and composition covariates, 95% t-intervals; within-plate permutation P for the pooled estimates). (B) Shared programmes in discovery and validation and, in validation, in the three broader UPS functional classes (proteasome, DUB, E3); heatmap of standardised differences; * P < 0.05, ** P < 0.01, *** P < 0.001. (C) F6− module by molecular subgroup (19S base, 19S lid, DUB, E3) in discovery (open) and validation (filled); n, affected participants; P, label permutation (10,000 permutations; 1.0 × 10⁻⁴ is the smallest attainable value). (D) Validation series: inferred transcription factor-associated activity (target-gene-based estimates from DoRothEA A–C regulons, decoupleR) for E2F1–E2F4, TFDP1 and MYC, compared with the corresponding factor’s mRNA. Discovery estimates are in Supplementary Table S9. (E) Status-associated factor of a chromatin-only MOFA fitted without RNA input (ATAC-seq, H3K27ac, H3K27me3, H2AK119ub) versus F6− RNA score across the same 32 discovery individuals (Spearman ρ; in-sample status AUC). (F) Programme-level chromatin shifts at F6− and F6+ genes: mean per-gene affected-versus-unaffected Welch t across the set minus the mean across all genes, as a z-score against 2,000 status permutations; numbers, P. (G) Per-gene RNA–promoter H3K27ac Spearman correlation at programme genes compared with random expression-matched gene sets, in all, unaffected and affected individuals; numbers, P against 10,000 matched draws (1.0 × 10⁻⁴, smallest attainable value). This panel compares programme genes with matched gene sets within each group. (H) Gene-specific readouts across all T-cell plates, grouped by UPS subgroup; boxes mark readouts prespecified for each gene. (I) Validation E2F targets and F6− after sequential adjustment and covariate-support restriction: technical and composition adjustment; additional cellular-state proxies; pooled overlap; within-plate overlap; same-plate caliper. Points, estimates in unaffected SD units; bars, approximate 95% family-cluster intervals; parentheses, affected/unaffected counts.

We next estimated inferred transcription factor-associated activity, defined here as a target-gene-based estimate computed from the RNA abundance of curated target genes rather than a measurement of transcription factor protein. In the validation series, inferred activity was lower in affected individuals for E2F1 (−0.47 SD; P = 0.033), E2F2 (−0.51 SD; P = 0.035), E2F3 (−0.62 SD; P = 0.033) and MYC (−0.42 SD; P = 0.032), with similar but less certain estimates for E2F4 (−0.41 SD; P = 0.054) and TFDP1 (−0.40 SD; P = 0.081) (Fig. 4D). The mRNA levels of these factors were largely unchanged, except for *TFDP1* (−0.69 SD; P = 0.010), so reduced E2F/MYC-associated target transcription occurred largely without corresponding reductions in transcription factor mRNA abundance. A complementary analysis in discovery gave lower inferred activity for TFDP1 (−1.02 SD; P = 0.002), E2F4 (−0.83 SD; P = 0.024), MYBL2 (−0.60 SD; P = 0.006) and FOXM1 (−1.27 SD; P = 0.017) (Supplementary Table S9); MYBL2 and FOXM1 activity was not reduced in validation. In an independent motif analysis, E2F1, E2F4 and TFDP1 motifs were enriched in accessible regions near F6− genes, so these three factors were supported by both motif and target-expression evidence; their F6− targets included *CDK1*, *MYBL2*, *BRCA1* and *TOP2A*. DREAM target genes were also lower [45].

We then asked whether chromatin measurements capture the same axis. A chromatin-only integration of ATAC-seq and the three histone layers, performed without RNA input in the same discovery participants, yielded a status-associated factor that varied with the F6− RNA score across individuals (Spearman ρ = −0.64) and separated affected from unaffected individuals with an in-sample AUC of 0.80 (Fig. 4E). At gene level, promoter-associated H3K27ac at F6− genes was lower in affected individuals than expected from the genome-wide distribution: the mean affected-versus-unaffected Welch t across F6− promoters, minus the mean across all genes, was more negative than in 2,000 status permutations (z = −2.91; permutation P = 0.004). The corresponding ATAC, H3K27me3 and H2AK119ub contrasts were weaker and not significant (Fig. 4F). Across individuals, F6− genes also exhibited preferential coupling between promoter H3K27ac and RNA abundance (median ρ = 0.22 vs 0.08 for random expression-matched gene sets; P ≤ 1.0 × 10⁻⁴, the smallest value attainable with 10,000 draws; Fig. 4G). Consistent with this link, differential analyses in discovery identified 96 differentially expressed genes and 444 differentially acetylated H3K27ac regions, and F6− genes were enriched among both downregulated genes and genes associated with H3K27ac loss; *CHCHD6*, *PLXNA1*, *TTC7B*, *KRT7*, *KRT81* and *MAD2L2* were supported by both RNA and H3K27ac evidence. No H3K27me3 or H2AK119ub region reached differential significance. Chromatin measurements therefore capture variation associated with the transcriptional programme, most clearly through reduced promoter H3K27ac at F6− genes.

The shared programme coexisted with responses specific to particular genes or classes (Fig. 4H). Among the prespecified gene-specific predictions (boxed in Fig. 4H), proteasome subunit transcripts were higher in *PSMD12*-associated T cells (+1.78 SD; P = 0.010), consistent with a compensatory proteasome response [46], but lower in *PSMC3*-associated cells, and type I IFN-associated transcription was most evident in proteasome-associated disorders. Among responses that had not been prespecified, p53 target transcription was higher in *PSMC3* (+1.95 SD; P = 0.017) and *PSMC5* cells (+0.74 SD; P = 0.033), whereas the predicted increase in *USP7*-associated cells was not observed, and proteasome subunit transcripts were also lower in *CUL4B*-associated cells. Distinct UPS lesions therefore share reduced E2F-associated transcription while retaining gene-specific signatures of proteasome compensation, stress and interferon signalling.

Cell-cycle transcription in cultured T cells depends on activation state and cellular composition, so we tested whether the validation E2F association held after accounting for these factors (Fig. 4I). The E2F estimate was −0.46 SD with plate adjustment and −0.56 SD (approximate 95% CI −0.95 to −0.16) after adjustment for technical factors and RNA-derived composition. Adding expression-derived cellular-state proxies, built from genes that do not overlap the tested programmes, reduced the estimate to −0.36 SD (−0.69 to −0.03). Removing nine participants outside the shared range of fitted status scores gave −0.36 SD (−0.69 to −0.04), restricting to participants with overlap within plates gave −0.56 SD (−0.94 to −0.18), and the strictest restriction, which required a nearby participant of the opposite status on the same plate, gave −0.48 SD (−1.00 to +0.03) in 15 affected and 17 unaffected participants. The negative E2F-associated estimate therefore persisted across adjustment and common-support strategies, although its magnitude and uncertainty varied; the measured state proxies account for part of the association. F6− estimates followed a similar pattern with wider intervals (Fig. 4I; Supplementary Table S4).

### F6− is prominent in early fetal neural progenitors of the normal developing brain

The signature was defined in T cells, whereas the clinical phenotype is neurodevelopmental. We therefore asked in which cell types and stages of normal human brain development the frozen programmes are expressed, using the Brain Transcriptome Single-cell (BTS) atlas, which integrates 393,060 cells from 80 donors in eight studies across 11 developmental stages from the first trimester to late adulthood [42] (Fig. 5A; Supplementary Fig. S2). Of the 134 F6− and 116 F6+ genes, 132 and 115 were measured in the atlas and were scored. Donor-level F6− UCell scores [47] peaked in the first trimester and declined through the second and third trimesters before levelling off after birth. All first-trimester cells come from a single study [41], so stage and study are partly confounded. F6+ scores showed no comparable developmental peak and were highest in microglia and endothelial cells, in keeping with the defence- and interferon-associated content of that component.

**Figure 5.**
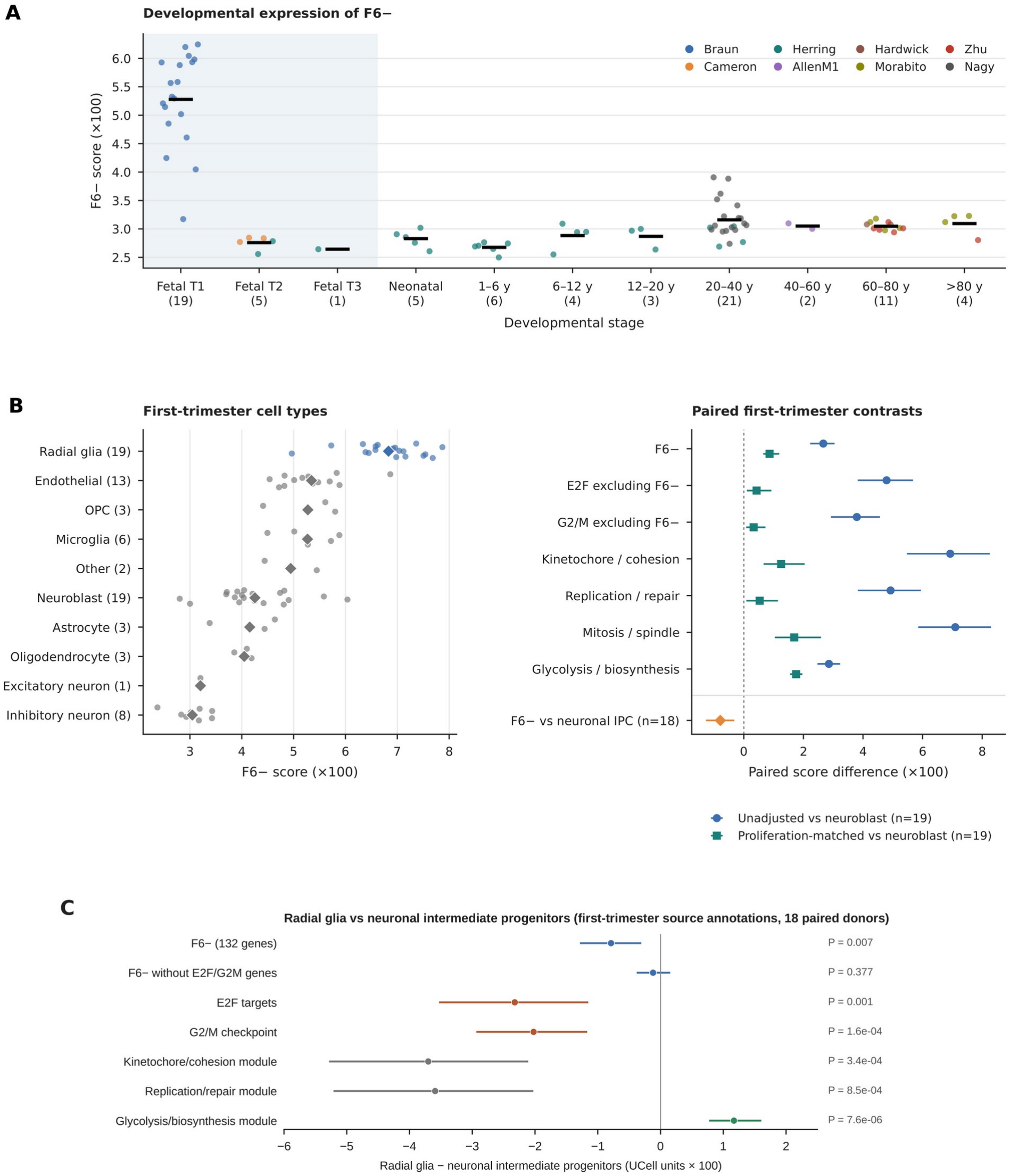
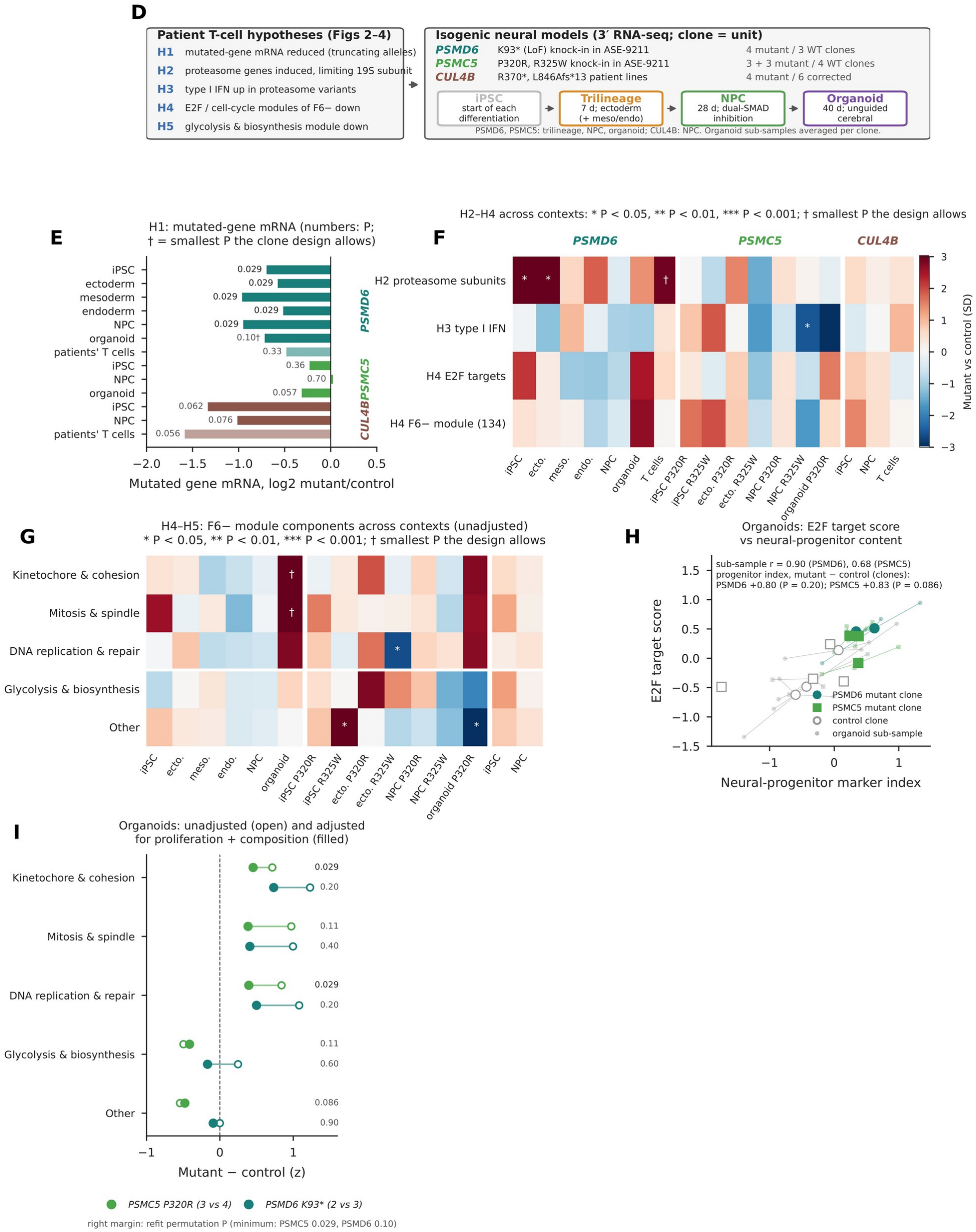
Normal developmental localisation of the frozen signatures and variant-associated responses in isogenic neural models. (A) Donor-stage mean F6− UCell scores (132 of the 134 F6− genes measured in the atlas) in the BTS atlas of the normal developing and adult human brain (393,060 cells; 80 donors, 81 donor–age labels; eight studies), coloured by source study; developmental stages with donor counts in parentheses. First-trimester cells derive from one study. (B) Left, first-trimester F6− scores by broad atlas cell type (points, donor–cell-type means; diamonds, means). Right, paired within-donor radial glia–neuroblast contrasts (19 donors) for F6− and its components: blue circles, unadjusted; teal squares, after within-sample matching on E2F and G2/M scores computed without F6− genes; orange diamond, F6− radial glia–neuronal intermediate progenitor contrast (18 donors; detailed in C); bars, 95% donor bootstrap intervals. (C) Radial glia minus neuronal intermediate progenitors in the first-trimester source annotations (18 paired donors) for F6−, F6− after removing E2F and G2/M genes, E2F and G2/M scores and selected components; points, mean paired differences (UCell × 100); bars, 95% donor bootstrap intervals; exact sign-flip P. (D) Isogenic models and hypotheses H1–H5: PSMC5 R325W (iPSC, ectoderm, NPC) and P320R (iPSC, ectoderm, NPC, cerebral organoids) and PSMD6 K93* (iPSC, trilineage, NPC, cerebral organoids) knock-ins in ASE9211, and CUL4B patient lines versus corrected lines (iPSC, NPC); clone numbers per genotype are given in the panel. (E) Transcript abundance of the mutated gene (log₂ difference of clone means; exact clone-label permutation P; 0.029 is the smallest attainable value for four versus three clones; †, smallest attainable value for two versus three clones). (F) Programme shifts across models and stages (mutant − control, SD of clone values; * P < 0.05; † smallest attainable P for the design). (G) F6− functional components across contexts, unadjusted. (H) Organoid E2F target score versus neural-progenitor marker index; large symbols, clone means; small points, organoid sub-samples. Correlations (r) are computed across organoid sub-samples and are descriptive; mutant − control differences and their P values use clone-level estimates. (I) Organoid F6− components: clone-averaged total differences (open) and differences adjusted for proliferation, progenitor, neuronal and non-neural indices (filled), with nominal P values from refitting the adjustment under every whole-clone assignment (PSMC5 P320R, three mutant and four control clones, 35 assignments, smallest P 0.0286; PSMD6 K93*, two mutant and three control clones, 10 assignments, smallest P 0.10).

Within the first trimester, F6− was broadly elevated across progenitor-rich populations and, among the broad atlas annotations, was highest in radial glia (Fig. 5B; Supplementary Fig. S3). Within donors, radial glia scored 0.0267 UCell units higher than atlas-annotated neuroblasts (19 paired donors; 95% donor bootstrap CI 0.0223–0.0304; exact P = 3.81 × 10⁻⁶). Because F6− is rich in cell-cycle genes, we matched cells on E2F and G2/M scores computed from genes not included in F6−. Matching for proliferation reduced the radial glia–neuroblast difference by about 68%, to 0.00865 units (95% CI 0.00652–0.01188), and F6− still exceeded reference gene sets matched for expression, detection, variability and association with proliferation (BH q = 0.032). Among the F6− functional modules, the kinetochore/cohesion, replication/repair and mitotic modules showed the largest radial glia–neuroblast differences, and the glycolysis/biosynthesis module a smaller one.

The finer annotations of the first-trimester study refined this picture (Fig. 5C). Neuronal intermediate progenitors scored higher than radial glia (18 paired donors; radial glia minus intermediate progenitors −0.0079 units; exact P = 0.0065). This difference followed the cell-cycle component: E2F and G2/M scores were higher in intermediate progenitors (P = 0.001 and P = 1.6 × 10⁻⁴), and removing E2F and G2/M genes from F6− reduced the contrast to −0.0012 units (95% CI −0.0037 to +0.0014; P = 0.38). Glycolysis/biosynthesis genes, by contrast, were higher in radial glia (P = 7.6 × 10⁻⁶). F6− is therefore prominent in proliferating early fetal neural progenitors, including radial glia and neuronal intermediate progenitors, and its ranking among progenitor classes depends mainly on how proliferative they are. The developmental atlas thus identifies the early neural progenitor populations in which the programme that is reduced in patient T cells is normally active.

### Isogenic neural models reveal stage- and variant-dependent responses

To test whether UPS variants alter these programmes in neural contexts, we analysed iPSC-derived models in which variants were introduced into, or corrected in, a defined genetic background (Fig. 5D). The PSMC5 p.Arg325Trp (R325W) and p.Pro320Arg (P320R) missense variants and the PSMD6 c.277A>T p.Lys93* (K93*) truncating variant were introduced by CRISPR/Cas9 editing into the ASE9211 control line and compared with the parental line and with unedited clones from the same editing experiments; two hemizygous *CUL4B* patient lines, carrying p.Arg370* and p.Leu846Alafs*13, were compared with gene-corrected derivatives. R325W was analysed at the iPSC, ectoderm and neural progenitor cell (NPC) stages; P320R at the iPSC, ectoderm, NPC and cerebral organoid stages; PSMD6 K93* at the iPSC, trilineage (ectoderm, mesoderm, endoderm), NPC and cerebral organoid stages; and the *CUL4B* lines at the iPSC and NPC stages. No R325W organoids were generated. The clone was the statistical unit throughout, with two to four clones per group.

The isogenic models separated proximal molecular effects of the variants from context-dependent downstream responses. Transcripts of the mutated gene were consistently lower for the truncating PSMD6 variant (−0.5 to −1.0 log₂ across iPSC, trilineage, NPC and organoid contexts) and for *CUL4B* (−1.0 to −1.3 log₂), but not for the PSMC5 missense variants (Fig. 5E). Proteasome subunit expression increased in PSMD6 iPSCs and ectoderm, consistent with compensation, but not in NPCs, and type I IFN-associated transcription, which was raised in proteasome-variant T cells, showed no consistent increase in neural contexts (Fig. 5F). In cerebral organoids, cell-cycle programmes moved in the direction opposite to that in patient T cells: E2F targets and the F6− cell-cycle components were higher in PSMC5 P320R and PSMD6 organoids and tracked organoid progenitor content (Fig. 5F–H). UPS variants therefore perturb the same cell-cycle-associated components in neural and immune contexts, with a direction that depends on the cellular context.

To distinguish composition from regulation within progenitors, we compared clone-level F6− component scores in organoids after adjusting for proliferation, progenitor, neuronal and non-neural indices, re-estimating the adjustment slopes for every possible assignment of whole clones to genotype (Fig. 5I). In PSMC5 P320R organoids (three mutant and four control clones), adjusted estimates were positive for kinetochore/cohesion (+0.45; P = 0.0286, the smallest value attainable with 35 assignments) and DNA replication/repair (+0.39; P = 0.0286), positive but less certain for mitosis/spindle (+0.38; P = 0.114), and negative for glycolysis/biosynthesis (−0.41; P = 0.114); these are nominal P values, not adjusted across the four components. The unadjusted differences were larger for the cell-cycle components (+0.71 to +0.97). PSMD6 organoids (two mutant and three control clones) had positive adjusted estimates for the three cell-cycle components, with P values of 0.20–0.40 (smallest attainable 0.10).

Increased kinetochore/cohesion and replication/repair transcription in PSMC5 P320R organoids therefore persisted after adjustment for the measured cellular-composition indices, whereas the biosynthetic component moved in the same direction as in patient T cells.

### Mature miRNA measurements identify MYC/E2F-coupled changes and a separate miR-182/183/96 increase

Returning to the discovery T cells, in which mature miRNAs were measured alongside the other layers, we asked whether the post-transcriptional layer records the same programme and whether it might contribute to it. Factor 6 miRNA weights agreed with the direction of measured change in a covariate-adjusted, family-aware differential analysis (Spearman ρ = 0.81 between weight and adjusted t; Fig. 6A). With median-of-ratios normalisation, 54 mature miRNAs were higher and 50 lower in affected individuals at nominal P < 0.05 (27 at FDR < 0.1) (robustness: Supplementary Fig. S5). Plain counts-per-million normalisation produced an apparent global decrease driven by a few highly abundant lymphocyte miRNAs, and was therefore not used.

**Figure 6.**
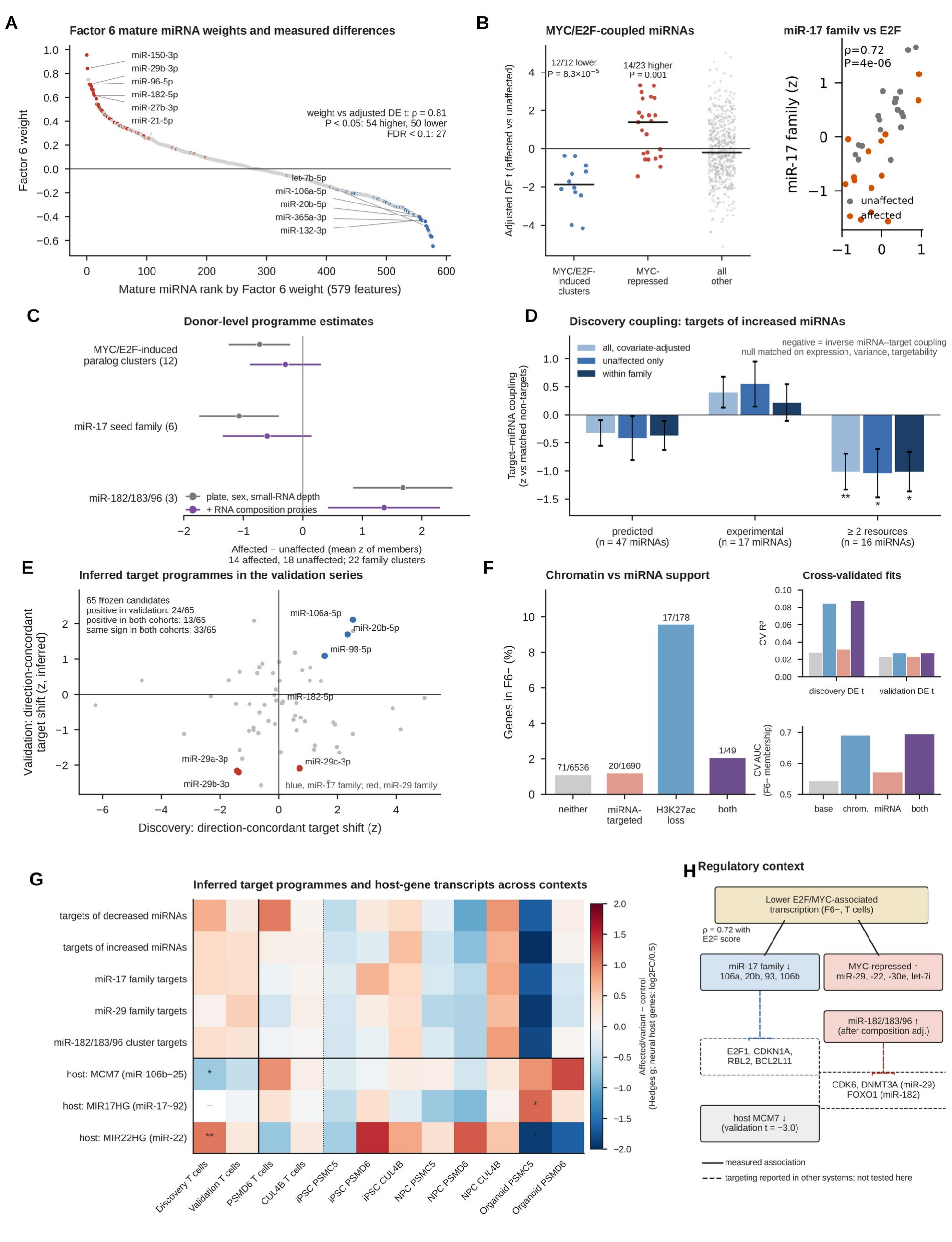
Mature miRNA measurements and miRNA-associated regulatory architecture. Discovery T cells, 14 affected and 18 unaffected individuals in 22 family clusters, unless stated. (A) Mature miRNAs ranked by Factor 6 weight; coloured points, nominal P < 0.05 in the covariate-adjusted, family-robust differential model (red, higher; blue, lower in affected). (B) Left, adjusted differential t for the 12 MYC/E2F-induced paralog-cluster miRNAs, 23 MYC-repressed miRNAs and all others (bars, medians; Mann–Whitney P versus others). Right, miR-17 seed-family z-score versus Hallmark E2F target score across 32 individuals (Spearman). (C) Donor-level programme estimates (mean member z, affected − unaffected) adjusted for plate, sex and small-RNA depth (grey) and additionally for RNA composition proxies (purple); bars, approximate 95% family-cluster intervals. (D) Coupling between increased miRNAs and their targets by evidence tier, relative to non-targets matched for expression, variance and targetability (mean ± s.e.m.; Wilcoxon * P < 0.05, ** P < 0.01); negative values indicate inverse miRNA–target coupling across individuals. (E) Direction-concordant target-shift statistic for the 65 frozen candidate miRNAs in discovery (x) and validation (y). For each miRNA, the shift of its predicted target set in the affected-versus-unaffected gene statistics is expressed as a z-score against matched null gene sets and signed by the direction of the miRNA change measured in discovery, so that positive values indicate target shifts in the expected direction (lower targets for increased miRNAs, higher targets for decreased miRNAs). Mature miRNAs were not measured in validation. Blue, miR-17 family (decreased); red, miR-29 family (increased). (F) Left, fraction of genes in F6− by promoter H3K27ac loss and targeting by increased miRNAs. Right, cross-validated fits of ridge models with baseline, chromatin, miRNA and combined features: top, R² for the discovery and validation differential t statistics; bottom, AUC for F6− membership. These are internal cross-validated measures within this dataset. (G) Inferred target programmes and host-gene transcripts across T-cell cohorts and iPSC-derived contexts (Hedges g; neural host genes, log₂ fold change/0.5; * P < 0.05, ** P < 0.01); mature miRNAs were not measured in neural models. (H) Regulatory context. Boxes summarise abundance changes measured in this study (mature miRNAs and host-gene RNA); the solid line indicates an association measured in this study (miR-17 family and E2F target score, ρ = 0.72); dashed lines indicate targeting relationships reported in other systems or predicted, which were not tested experimentally here. The miR-182–*FOXO1* RNA association is reported in Supplementary Fig. S6.

The decreased miRNAs were dominated by the three paralogous MYC- and E2F-induced clusters, miR-17∼92, miR-106a∼363 and miR-106b∼25: all 12 assayed members were lower in affected individuals (mean adjusted t −1.9; P = 8.3 × 10⁻⁵ relative to other miRNAs; Fig. 6B). Conversely, 14 of 23 miRNAs known to be repressed by MYC [48], including miR-29a/b/c, miR-22, miR-30e and let-7i, were higher (P = 0.001). Across all 32 individuals, the miR-17 seed family tracked the E2F target score (ρ = 0.72; P = 3.8 × 10⁻⁶), and *MCM7*, the host gene of miR-106b∼25, was lower in the validation series (t = −3.0). The miRNA layer therefore records, through a separate molecular readout, the reduced MYC/E2F-associated activity seen in RNA and chromatin.

Donor-level programme models showed which of these miRNA changes depend on cellular composition (Fig. 6C). With adjustment for plate, sex and small-RNA sequencing depth, the MYC/E2F-induced cluster summary was −0.73 (approximate 95% CI −1.23 to −0.23) and the miR-17 seed-family summary −1.07 (−1.73 to −0.42). Further adjustment for RNA-derived composition proxies reduced these estimates to −0.29 (−0.88 to +0.29) and −0.60 (−1.33 to +0.13). In contrast, the miR-182/183/96 cluster, which showed the largest fold change among increased miRNAs, was higher in both models (+1.68, +0.86 to +2.51; and +1.37, +0.44 to +2.30). The MYC/E2F-coupled miRNA shift is therefore closely linked to cellular state, whereas the miR-182/183/96 increase remained evident after adjustment for composition proxies and represents a second, distinct axis of small-RNA variation. Because miR-182 is induced by IL-2 in activated helper T cells [49], this axis may reflect differences in cytokine-driven expansion during culture, a possibility examined in the Discussion.

We next examined target-level evidence, distinguishing experimentally supported, predicted and consensus relationships. In discovery, consensus targets of increased miRNAs were preferentially anticorrelated with their miRNAs relative to non-targets matched for expression, variance and targetability, and this inverse coupling was seen after covariate adjustment, within families and in unaffected individuals alone (Fig. 6D); it is therefore a baseline property of T cells rather than a disease-associated change. Predicted-only targets showed weaker coupling and the small experimental tier showed none. We then tested the 65 frozen candidate miRNAs in the validation series, in which mature miRNAs were not measured, using a direction-concordant target-shift statistic: the matched-null z-score of the target-set shift, signed so that positive values indicate a target shift in the direction expected from the miRNA change measured in discovery (lower targets for increased miRNAs, higher targets for decreased miRNAs). Twenty-four of the 65 candidates had positive validation values, 13 were positive in both cohorts and 33 had the same sign in both cohorts (Fig. 6E). Targets of the decreased miR-17 family were shifted upwards, concordant with reduced miR-17 family abundance, in both cohorts (miR-106a: validation z = 2.1, P = 0.026), whereas targets of the increased miR-29 family were not lower, the opposite of the expected direction. Target-level analyses therefore identify a subset of concordant miRNA-associated transcriptional changes, most clearly for the miR-17 family. Matched miR-182-5p and *FOXO1* RNA measurements did not show inverse coupling (activation-adjusted slope +0.11; approximate 95% CI −0.12 to +0.34; Supplementary Fig. S6).

Combining chromatin and miRNA evidence showed that the two layers mark different genes (Fig. 6F). Genes with promoter H3K27ac loss were strongly enriched in F6− (17 of 178 genes, 9.6%, vs 1.1% of genes with neither feature; odds ratio about 10, P < 10⁻¹⁵), whereas targeting by increased miRNAs added little (1.2%). In cross-validated models of F6− membership, the AUC was 0.54 with baseline covariates, 0.69 with chromatin features, 0.57 with miRNA targeting and 0.69 with both, and adding miRNA targeting to chromatin did not improve discrimination (block-permutation P = 0.43). Cross-validated R² for the discovery and validation differential statistics was low throughout (at most 0.09) and was driven mainly by chromatin features (Fig. 6F, right). Promoter H3K27ac alterations are therefore more strongly associated with F6− membership than miRNA target annotations; these are internal cross-validated measures within this dataset, not external predictive validation. In iPSC-derived neural contexts, where mature miRNAs were not measured, inferred target programmes moved together within each context and host-gene transcripts followed developmental state: *MIR17HG* was higher and *MIR22HG* lower in PSMC5 P320R organoids, the reverse of the T-cell pattern (Fig. 6G). Fig. 6H summarises these relationships and distinguishes measured abundance changes and associations from regulatory relationships reported in other systems. Together, mature miRNA profiling adds a readout of reduced MYC/E2F-associated activity in proliferating T cells and a distinct miR-182/183/96 increase.

### Case-level measurements of T-cell activation, cycling and cytokine production

We next examined the immune context in which the shared programme was discovered, using flow cytometry of T cells from one affected individual and the unaffected father (Fig. 7A–C). All measurements concern this single donor pair, analysed in three experimental repetitions; they describe one family rather than a genotype effect across individuals.

**Figure 7.**
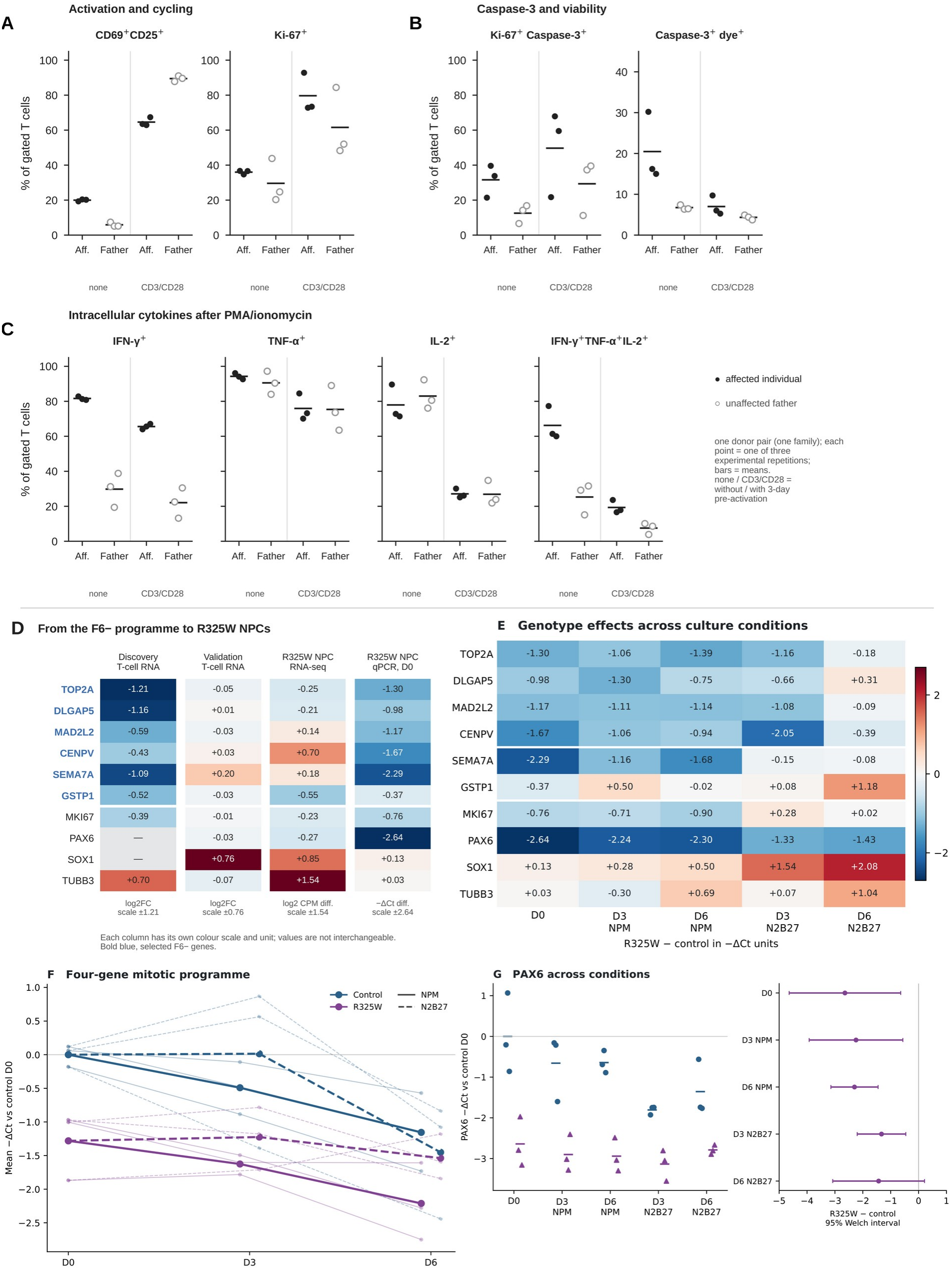
Immune and neural-progenitor measurements. (A–C) Flow cytometry of T cells from one affected individual (filled) and the unaffected father (open) from one family, in three experimental repetitions using cells from the same donor pair; each point is one repetition and bars are means. Because the correspondence between runs across conditions is still being confirmed, points are not linked. (A) CD69⁺CD25⁺ and Ki-67⁺ (cycling-associated) frequencies without or with three-day CD3/CD28 pre-activation. (B) Ki-67⁺Caspase-3⁺ and Caspase-3⁺ viability dye-positive frequencies; the Caspase-3⁺ dye-negative fraction showed a strong staining-batch effect and is not shown. (C) Intracellular IFN-γ, TNF-α, IL-2 and IFN-γ⁺TNF-α⁺IL-2⁺ frequencies after a common four-hour PMA/ionomycin restimulation, reflecting cytokine-producing capacity. (D) Cross-platform evidence for the ten qPCR targets: discovery and validation T-cell log₂ fold changes, R325W NPC RNA-seq log₂ CPM difference (three mutant versus three matched control clones) and D0 qPCR −ΔCt difference; each column has its own colour scale and unit; bold blue, selected F6− genes; —, not detected. (E) Genotype effects (R325W − control) for each target at D0 and after 3 and 6 days in NPM or N2B27; three clones per genotype. −ΔCt is the mean reference Ct minus the target Ct, so negative differences indicate lower expression in R325W. (F) Four-gene mitotic score (*TOP2A*, *DLGAP5*, *MAD2L2*, *CENPV*) relative to the control D0 mean; thin lines, clones; thick lines, genotype means; solid, NPM; dashed, N2B27; each clone’s single D0 value is shared by both paths. (G) Left, PAX6 −ΔCt by clone and condition, centred on the control D0 mean (circles, control clones; triangles, R325W clones; bars, genotype means). Right, R325W − control differences with pointwise 95% Welch intervals. Nominal P values are given in the text; BH adjustment was applied across 50 target-by-condition tests.

Before CD3/CD28 stimulation, CD69⁺CD25⁺ activated cells were more frequent in the affected individual than in the father (mean 19.97% vs 5.90%). After stimulation they reached 64.60% and 89.47%, respectively, so the affected individual started from a higher baseline and showed a smaller absolute increase (44.63 vs 83.57 percentage points) (Fig. 7A). After stimulation, cells in a cycling-associated (Ki-67⁺) state averaged 79.67% in the affected individual and 61.57% in the father, and Ki-67⁺Caspase-3⁺ cells 49.70% and 29.33%. Caspase-3⁺ viability dye-positive cells were more frequent in the affected individual before stimulation (Fig. 7B). The Caspase-3⁺ dye-negative fraction differed strongly between staining batches in both donors and was not interpreted.

After PMA/ionomycin restimulation, IFN-γ⁺ cells averaged 81.63% in the affected individual and 29.80% in the father without prior activation, and 65.57% and 22.07% after CD3/CD28 pre-activation (Fig. 7C), indicating a higher IFN-γ-producing capacity. IFN-γ⁺TNF-α⁺IL-2⁺ polyfunctional cells were also more frequent in the affected individual, whereas TNF-α⁺ and IL-2⁺ frequencies were similar between donors. IFN-γ is a type II interferon, so this endpoint is distinct from the type I IFN-associated transcription seen in discovery. These targeted measurements identify altered coordination of T-cell activation, cell-cycle entry and IFN-γ production in this affected individual.

### Targeted RT-qPCR identifies culture-dependent mitotic transcription and persistently lower PAX6 in PSMC5 R325W progenitors

Finally, we returned to neural progenitors to examine the mitotic component of F6− with a targeted assay. R325W is the recurrent *PSMC5* variant in the cohort and impairs the generation of SOX2- and nestin-positive NPCs [18]. We measured selected F6− transcripts and neural state markers by TaqMan RT-qPCR in three heterozygous R325W NPC lines (G1, G8 and H1) and three wild-type lines from the same background (the parental ASE9211 line and unedited clones B10 and C10) at baseline (D0) and after three and six days in neural progenitor maintenance medium (NPM) or in growth factor-supplemented N2B27 (Fig. 7D–G). We selected six F6− genes with negative Factor 6 weights and lower expression in discovery: four mitotic genes (*TOP2A*, *DLGAP5*, *MAD2L2*, *CENPV*), *SEMA7A* and *GSTP1*. Expression is reported as −ΔCt, the reference-gene Ct minus the target Ct, so that higher values indicate higher expression and a difference of one unit corresponds approximately to a two-fold difference.

Agreement across platforms was selective (Fig. 7D). *TOP2A* and *DLGAP5* were lower in discovery T cells, in NPC RNA-seq of the same clone lines and by D0 qPCR, whereas their individual estimates in validation T cells were close to zero. *MAD2L2* and *CENPV* were lower by qPCR but had positive RNA-seq estimates, and *SEMA7A* also differed in direction at D0. Because each column is on its own scale (log₂ fold change, log₂ CPM difference or −ΔCt), these comparisons concern direction rather than magnitude.

The four-gene mitotic score was lower in R325W NPCs at baseline (mutant minus control −1.28 −ΔCt units; 95% Welch CI −2.42 to −0.14; nominal P = 0.039) and remained lower at days 3 and 6 in NPM (−1.13 and −1.06; Fig. 7E,F). In N2B27, the mutant–control difference changed from −1.24 at day 3 to −0.09 at day 6. This narrowing was mainly due to declining expression in control lines: between D0 and N2B27 day 6, the mitotic score changed by −1.45 units in controls and −0.26 units in R325W lines, a difference in change of +1.19 (95% CI −0.58 to +2.97). The mitotic difference was therefore culture-dependent, with an uncertain genotype-by-condition interaction; the direction of the mutant trajectory depended on the reference gene used, whereas the larger decline in controls was seen with either reference.

PAX6 was the most consistent individual result. It was lower in R325W NPCs in every condition (−2.64 −ΔCt units at D0, −2.24 and −2.30 in NPM, −1.33 and −1.43 in N2B27; Fig. 7G), with the smallest nominal P at NPM day 6 (P = 0.00234; BH q = 0.059 across 50 target-by-condition tests). The PAX6 direction held when each clone was left out in turn, with each reference gene alone and with additive plate adjustment. Because the H1 D0 sample was reverse-transcribed from 500 ng rather than 1,000 ng RNA, we also examined the baseline estimates without this clone: the PAX6 (−2.56) and mitotic (−1.42) D0 differences were preserved in direction and size, with wider intervals given two mutant lines (Supplementary Table S7); Supplementary Figs. S7–S12 give the plate-level diagnostics, reference-gene behaviour, trajectories and sensitivity analyses. *SEMA7A* was lower in NPM (−1.16 and −1.68), *MKI67* differences were smaller than those of the mitotic genes, *TUBB3* estimates were positive at day 6, and *SOX1* was variable. In NPC RNA-seq, neuronal transcripts (*TUBB3*, *DCX*, *STMN2*) were higher and PAX6 only modestly lower. The mitotic and PAX6 measurements therefore identify separable transcriptional dimensions of the R325W neural progenitor phenotype: a culture-dependent mitotic difference and a persistent reduction of PAX6.

## Discussion

UPS-associated NDDs have so far been studied one gene at a time, and each disorder has its own upstream defect: impaired proteasome assembly or activity for the base and lid subunits, altered substrate selection for cullin-RING E3 ligases, and altered removal of ubiquitin from substrates or histones for USP7 and BAP1. We asked whether these mechanistically different perturbations converge downstream. By integrating six molecular layers in patient T cells, testing a frozen signature in an independent series, and following the programme into the normal developing brain and isogenic neural models, we found that they do converge, on a cell-cycle-coupled regulatory programme centred on E2F-associated transcription, and that the cellular consequences of this programme depend strongly on context.

### A clinical and genetic resource across the UPS

The cohort itself is a contribution of this study. Of the 42 affected individuals, 24 are provisionally classified as newly reported, and they include the only individuals with *PSMC2*, *PSMD6*, *PSMD12*, *CUL3* and *CUL4B* variants in this series. Bringing disorders of all three UPS tiers together in one clinically and molecularly characterised cohort, with unaffected relatives sampled alongside, made it possible to ask questions that gene-by-gene series cannot address: whether the core phenotype is shared across tiers, and whether shared molecular programmes can be detected despite different upstream defects. The clinical overlap was substantial, with intellectual disability or developmental delay and speech delay in most assessed individuals, regardless of whether the variant affected the proteasome or a UPS enzyme. The provisionally newly reported PSMD6 and CUL4B individuals will be described in more detail in dedicated reports; here, their main role is to extend the molecular validation to genes absent from discovery. The provisional variant classes and the number of individuals per gene mean that the genetic findings should be read as a well-characterised research cohort rather than as a reference for clinical variant interpretation. Prior reporting remains to be confirmed for six individuals with PSMD12 or CUL3 variants.

### Molecular convergence across genetic heterogeneity

The heterogeneity of the cohort works against the detection of a shared signal: pooling disorders increases sample size but dilutes gene-specific effects, and only 96 genes were differentially expressed in discovery. Unsupervised integration addressed this by extracting axes of variation shared across layers rather than features altered in every individual [39, 40]. Of eight factors, only Factor 6 tracked clinical status, it was carried by five of the six layers, and it was higher in the affected child in every profiled family. The frozen F6− component then shifted in the same direction in a separate series, processed in different batches and enriched for genes absent from discovery. This extends earlier observations of convergence within the UPS. Variants in different proteasome subunits were previously linked to proteasome dysfunction and type I IFN-associated responses [15, 17, 18], and the present data add a broader, multi-layer convergence that also includes E3- and DUB-associated disorders.

The replication was selective, and its structure is informative. F6− was reproduced with a moderate pooled effect whose family-cluster interval reached zero, whereas F6+ was not reproduced. Within F6−, the DNA replication and biosynthetic modules reproduced most clearly, and the broader E2F target programme was lower across all four UPS classes and in genes not represented in discovery. A signature defined in one small cohort inevitably absorbs some cohort-specific variation [50], and here the reproduction was clearer at the level of the gene set than for individual genes. The co-expression analysis points in the same direction: the F6− module showed moderate WGCNA preservation in the harmonised validation cohort, carried by the pattern rather than the strength of its correlations, with weaker coupling than in discovery and no preservation of hub ranking beyond strength-matched random modules, whereas F6+ was not preserved. We therefore see the discovery signature as an imperfect measure of a broader shared programme, of which E2F-associated transcription is the most consistently measured element. Shared downstream programmes do not require identical upstream mechanisms: a lower proliferative transcriptional output could arise from proteotoxic stress in proteasome disorders, from altered turnover of cell-cycle regulators by cullin-RING ligases, or from altered chromatin regulation by DUBs, and the class-dependent magnitudes we observed, including the near-zero F6− estimate in the validation base group, are compatible with such distinct routes converging imperfectly.

Differences in the certainty of the molecular diagnoses may also contribute to the partial replication of the discovery signature. The discovery series included variants classified as pathogenic or likely pathogenic by diagnostic laboratories or functionally characterised in previous studies, including PSMC3 and PSMC5 [17, 18]. The validation series also included variants of uncertain significance, some without functional evidence. If some UPS variants are not causal for the neurodevelopmental phenotype, this could dilute the shared molecular signal. However, restriction to the eight participants with provisionally pathogenic or likely pathogenic variants yielded comparable estimates to those in the full validation series (Fig. 3G), and therefore does not establish this explanation. The automated ACMG/AMP classification did not incorporate functional evidence or detailed phenotype-specific evidence. Clinical review of variant-level diagnostic confidence would help assess this possibility, although further exclusions would reduce statistical power.

### Coordination of cell-cycle and biosynthetic programmes

The UPS is a core component of the cell-cycle machinery. Ordered degradation of cyclins and CDK inhibitors by SCF and APC/C ligases paces the G1/S transition and mitotic exit, and the spindle-assembly checkpoint restrains APC/C until chromosomes are correctly attached [10, 11]. The F6− programme maps onto these processes: its negative pole is organised into spindle-checkpoint, kinetochore and replication modules, its inferred regulators include E2F family members and TFDP1 in both cohorts, with MYBL2 and FOXM1 in discovery only, and its target genes include *CDK1*, *TOP2A* and *BRCA1*. The co-reduction of DREAM target genes and the preserved mRNA of E2F family members suggest that the change lies in the activity or occupancy of cell-cycle transcriptional complexes rather than in their abundance [45]. However, regulon scores summarise target RNA and cannot distinguish reduced activator function from enhanced repression or from a smaller fraction of cycling cells.

That glycolysis/biosynthesis and mTORC1 programmes were reduced alongside replication genes indicates coordinated regulation of growth and division rather than an isolated mitotic defect. MYC targets moved in the same direction in validation, and MYC- and E2F-induced miRNA clusters were reduced in discovery. Together these observations describe a lower MYC/E2F-associated proliferative–biosynthetic output in affected T cells expanded with the same culture protocol. Because T-cell expansion with phytohaemagglutinin and IL-2 couples activation, growth and division, these programmes are expected to be sensitive to differences in activation state and composition. The E2F estimate became smaller after adjustment for state proxies but remained negative in subsets with comparable covariates. This makes it less likely that differences in cellular state fully explain the association, although they cannot be ruled out, and the proxies may also capture part of the biological response itself.

### Complementary chromatin and miRNA layers

Promoter H3K27ac and mature miRNAs provide two complementary regulatory dimensions of the convergent programme. H3K27ac, a mark of active promoters and enhancers, was lower at F6− genes, co-varied with their expression across individuals and was the chromatin feature most strongly associated with F6− membership. A chromatin-only integration, fitted without RNA, recovered a factor that covaried with the F6− RNA score. These observations place the transcriptional change within an altered active-chromatin landscape, consistent with prior evidence that UPS enzymes, including BAP1, influence H3K27ac landscapes in patient T cells [25]. They do not establish whether altered acetylation is a cause or a consequence of reduced transcription. The repressive Polycomb marks H3K27me3 and H2AK119ub contributed substantial variance to Factor 6 but showed no differential regions and no programme-level shift at F6− genes; their contribution can neither be confirmed nor excluded by the present data.

The mature miRNA layer resolved two axes with different properties. The MYC/E2F-induced paralog clusters miR-17∼92, miR-106a∼363 and miR-106b∼25 were uniformly lower and tracked E2F target expression, while MYC-repressed miRNAs were higher, a pattern consistent with well-established circuits in which MYC and E2F induce these clusters and the miR-17 family feeds back on E2F1, CDKN1A and RBL2 [35, 36, 48, 51]. This shift became much smaller after adjustment for composition and is best interpreted as a readout of the proliferative T-cell state. In contrast, the miR-182/183/96 increase remained evident after adjustment for composition proxies. miR-182 is induced by IL-2 and promotes clonal expansion of activated helper T cells by repressing Foxo1 [49], but matched *FOXO1* RNA showed no inverse association in our data. Altered IL-2-driven signalling in culture is therefore one hypothesis for the miR-182/183/96 increase, not a conclusion; testing it would require measurements of IL-2 signalling and FOXO1 protein, and targeted perturbation. At target level, miRNA–target coupling was largely a baseline property of T cells, inferred target programmes did not reproduce as a whole, and miRNA targeting did not explain which genes belong to F6−. The miRNA layer thus strengthens the evidence that MYC/E2F-associated activity is reduced but provides little support for widespread direct target repression.

### Early fetal progenitor biology

The developmental atlas places the programme reduced in patient T cells in a specific biological context. F6− was highest in the first trimester and in progenitor-rich populations, including radial glia and neuronal intermediate progenitors. Radial glia are the principal neural stem cells of the developing cortex, and their proliferative and neurogenic divisions, together with transit amplification through intermediate progenitors, determine cortical size and neuronal output [52]. Most primary microcephaly genes act on the mitotic apparatus of these progenitors [53], and the F6− signature itself contains *ASPM* and other genes linked to neurodevelopmental conditions in PanelApp [54]. Proteasome dysfunction has been associated with microcephaly in *PSMB1* deficiency [19] and in *psmd12* loss-of-function zebrafish [15]. Microcephaly was not a recurrent feature of our cohort, which argues against a simple, uniform reduction of progenitor proliferation.

The most informative aspect of the atlas analysis is the decomposition of the signal. Matching on independent E2F and G2/M scores removed about two-thirds of the radial glia–neuroblast contrast, and the higher F6− score of intermediate progenitors relative to radial glia disappeared when E2F and G2/M genes were removed. The proliferative component is therefore not a confounder to be discarded but the biological core of the programme: in the normal brain, F6− reports the cycling state of early progenitors. A residual radial glia–neuroblast difference remained beyond the selected matched reference sets, and glycolysis/biosynthesis genes were higher in radial glia than in intermediate progenitors, consistent with distinct metabolic states along the progenitor hierarchy. These residual contrasts depend on the chosen comparator and background model and should not be interpreted causally. The atlas also contains no tissue from affected individuals and confounds stage with source study in the first trimester. It identifies where and when the programme is normally active; whether UPS variants alter it in vivo requires direct developmental measurements.

### Context-dependent responses in neural models

The isogenic models showed that the same class of perturbation can move cell-cycle programmes in opposite directions in different contexts. Cell-cycle modules were higher in PSMC5 P320R and PSMD6 cerebral organoids and lower in PSMC5 R325W NPCs and in patient T cells. These observations come from different variants, models and developmental stages and are not successive points on one trajectory. Within the neural models, the clearest cell-cycle shifts were observed in day-40 cerebral organoids, whereas no difference in the signature or its cell-cycle modules reached significance at the iPSC stage. The organoid signal tracked progenitor content, rather than demonstrating a change specific to mature neurons. Two explanations, not mutually exclusive, are plausible. First, bulk measurements in organoids integrate cellular composition: mutant organoids may contain more cycling progenitors, or progenitors that exit the cycle later, as described for several autism-associated variants in cortical organoids [55, 56]. Positive estimates remained after adjustment for progenitor, neuronal and proliferation indices, which suggests that the measured composition differences are not the only contributor; however, these indices are imperfect, other cell populations were not measured, and clone numbers were small. Second, the role of the UPS in cell-cycle control differs between cell types.

Proteasome activity is high in pluripotent cells and declines during differentiation [14], and ubiquitin-dependent degradation of REST and Notch components regulates the balance between progenitor maintenance and neurogenesis [12, 13]. A given UPS defect could therefore restrain growth-factor-driven proliferation in activated T cells while delaying cell-cycle exit in neural progenitors. In this view, what is shared is the regulatory target—coordination of cell-cycle and biosynthetic programmes—rather than the direction of change.

Conserved effects were also evident. Truncating PSMD6 and *CUL4B* variants lowered transcripts of the mutated gene in every context, and proteasome compensation occurred in PSMD6 pluripotent and ectodermal cells, consistent with the NRF1–DDI2 bounce-back response to proteasome insufficiency [46]. Type I IFN-associated transcription, by contrast, was seen mainly in proteasome-variant T cells and not consistently in neural contexts. These patterns suggest that proximal molecular consequences are more consistent across contexts than downstream cellular programmes. No effect on the convergent programme was detected in *CUL4B* neural lines, so neural convergence has so far been observed only for proteasome-subunit variants.

### Mitotic transcription and PAX6 in R325W progenitors

The targeted qPCR experiment refines the neural evidence for the recurrent PSMC5 variant. Mitotic F6− transcripts were lower in R325W NPCs at baseline and in maintenance medium, and the gap narrowed in N2B27 mainly because control expression declined. R325W lines may therefore respond less to the change in culture environment, although the interaction estimate is uncertain and the direction of the mutant trajectory depends on the reference gene. PAX6, a determinant of human neuroectoderm and radial glial identity [52, 57], was lower in every condition and robust to clone omission, reference choice and exclusion of the H1 line with lower reverse-transcription input. The divergence between a condition-dependent mitotic difference and a persistent PAX6 difference suggests that mitotic transcription and neural developmental regulation are partially separable dimensions of the R325W phenotype. These findings are consistent with the reduced proportion of SOX2- and nestin-positive cells previously observed in R325W NPCs and with other neuronal phenotypes of *PSMC5* variants [18]. They do not, however, provide direct evidence of altered proliferation rates, progenitor depletion or accelerated differentiation: bulk RNA cannot distinguish a change in the proportion of PAX6-expressing progenitors from reduced PAX6 expression per cell, matched RNA-seq showed only a modest PAX6 reduction, and the two assays came from different differentiation series. Lineage-resolved and single-cell measurements, combined with direct assays of division and cell-cycle exit, will be required to relate these transcriptional shifts to neurogenic timing.

### The immune cellular context

The T-cell results place the shared programme in an immune context that is experimentally accessible but only indirectly related to neurodevelopment. In the discovery cohort, Factor 6 combined reduced cell-cycle transcription with higher type I IFN-associated transcription, and in validation the interferon signal was most evident in proteasome-associated disorders, in line with earlier work on *PSMC3* and *PSMC5* variants [17, 18]. Flow cytometry in one affected individual and the unaffected father, repeated three times, added cellular detail: the affected individual had more activated CD69⁺CD25⁺ cells before stimulation and a smaller absolute increase after stimulation, more Ki-67⁺ and Ki-67⁺Caspase-3⁺ cells after stimulation, and a higher frequency of IFN-γ-producing cells after restimulation. Ki-67 indicates entry into the cell cycle rather than completed division, and the intracellular cytokine measurements describe the capacity to produce cytokines after restimulation. These observations suggest that activation, cycling, survival and cytokine production are coordinated differently in this individual, and that reduced E2F-associated transcription in cultured T cells is unlikely to reflect simply fewer cells entering the cell cycle. Two interferon-related readouts should be kept apart: type I IFN-associated transcription in the sequencing data, and intracellular IFN-γ, a type II interferon, measured after restimulation. How these readouts relate to one another, and whether the functional findings generalise across individuals and genes, remain to be established. Nothing in the present data indicates that immune changes contribute causally to the neurodevelopmental phenotype.

### An integrated model

Taken together, the data support a model in which genetically distinct UPS perturbations converge on the coordination of cell-cycle and biosynthetic programmes, recorded concordantly by E2F/MYC-associated transcription, promoter H3K27ac and MYC/E2F-coupled mature miRNAs, alongside gene-specific responses such as proteasome compensation and interferon signalling. How this convergence shows itself depends on cell identity and stage: reduced proliferative–biosynthetic output in activated T cells, increased cell-cycle programmes in cerebral organoids, and condition-dependent mitotic transcription with persistently lower PAX6 in R325W progenitors. In the normal brain, the same programme marks early fetal radial glia and intermediate progenitors, the populations whose proliferation and differentiation timing shape cortical development. The conceptual advance is therefore not a universal proliferation defect, but the identification of a shared regulatory axis whose context-dependent tuning could link different molecular lesions to overlapping neurodevelopmental outcomes.

### Limitations

Several limitations affect interpretation. The discovery cohort was small and unbalanced: half of the affected individuals carried *PSMC5* variants, and no individual with an E3 ligase variant was included. Affected individuals were children and most unaffected relatives were adult parents. Age could not be obtained for the cohorts, so disease status and generation coincide within families, and age-related differences in T-cell state could contribute. The selection-aware permutation and the co-expression permutation tests assume exchangeable individuals and do not account for family structure or age; family structure was addressed only through sensitivity analyses. No individual was included in both cohorts, but two families contributed members to each, and family information was incomplete for five validation participants. Composition and state proxies were derived from RNA and may capture part of the biological effect. Mature miRNAs were measured only in discovery, and the target resources used were not the most recent releases. Variant classifications are provisional, and the reporting status of six of the 24 provisionally newly reported individuals is still being confirmed. The neural analyses relied on two to four clones per group, a single differentiation series per experiment and bulk measurements, and qPCR amplification efficiencies were not available. The flow cytometry experiments concerned one donor pair; the correspondence between experimental runs and repetitions is still being confirmed, and a staining-batch effect affected the Caspase-3 viability readouts. Finally, raw sequencing and cytometry files are held in institutional and core-facility archives and have not yet been deposited, so full reproducibility from raw data has not yet been established. Future work will require age-matched paediatric controls, a validation cohort profiled for all six layers across several UPS classes, proteomic and functional measurements of proteasome activity in the same cells, and single-cell, lineage-resolved neural models carrying variants from all three UPS classes. The original R pipeline of the co-expression analyses was not available, so WGCNA module preservation and NetRep-type statistics were recomputed from the documented inputs and settings; the reconstruction reproduced the original statistics closely (Supplementary Table S10).

## Methods

### Participants, ethics and clinical data

The BioTND-UPS biocollection was established at Nantes University Hospital and developed within the European Joint Programme on Rare Diseases project UPS-NDDiag to collect blood samples and clinical data from individuals with UPS-NDDs and their relatives. It is held at the hospital’s biological resource centre and includes samples from more than 500 individuals, about 185 of whom have a confirmed or suspected UPS-NDD. Samples are stored as peripheral blood mononuclear cells and expanded T-cell lines, and clinical features are coded using Human Phenotype Ontology terms. The biocollection is part of the “Génétique médicale” research programme of Nantes University Hospital, approved by its ethics committee (DC-2011-1399). Participants were recruited through the BioTND-UPS biocollection, for which all participants or their legal representatives gave written informed consent, and samples were pseudonymised by the referring clinicians before transfer. Affected individuals were children with an NDD and a variant in one of nine UPS genes; when two affected siblings were available, both were eligible. Carrier parents were not used as controls. Unaffected participants were non-carrier parents of affected individuals, unaffected relatives, or unrelated unaffected adults, so that related controls share part of the genetic background of affected individuals. Participants, families, sexes, cohorts, assays, variants and publication status were compiled in a single master table. One parent had been recorded under two identifiers, which were merged, giving 95 participants (42 affected and 53 unaffected). Reporting status (previously published or newly reported; the 24 newly reported individuals are provisional) was assigned per affected individual from the original publications and referring clinicians; for six individuals with *PSMD12* or *CUL3* variants it is still being confirmed. Where an individual was sampled in more than one campaign, they were retained only in the first cohort in which they were profiled.

Variants are reported at the protein level for coding changes and at the cDNA or genomic level for splice variants and copy-number changes. Variant class was assigned as missense, loss of function (nonsense, frameshift or canonical splice) or copy-number deletion. Deleteriousness was scored with CADD v1.7 (PHRED, GRCh38); for protein changes that can result from more than one nucleotide substitution, the maximum score is shown. Population frequencies were taken from gnomAD v4 (exomes and genomes). Inheritance was recorded as de novo when documented in clinical records or the original publications and as maternally inherited for *CUL4B* variants transmitted by an unaffected mother. A provisional ACMG/AMP classification was computed automatically with a restricted set of criteria: PVS1 for null variants in genes with established loss-of-function mechanisms (*CUL3*, *CUL4B*, *PSMD12*, *USP7*), without adjustment for escape from nonsense-mediated decay; PS2 for documented de novo occurrence; PM2_Supporting for absence from gnomAD v4; and PP3 for missense variants with CADD PHRED ≥ 25.3 (supporting) or ≥ 28.1 (moderate). Functional, segregation, hotspot, same-residue and phenotype-specificity criteria were not applied, and variants without population frequency data are flagged (VUS*). Variants were annotated on the following transcripts: *PSMC2* NM_002803.4, *PSMC3* NM_002804.5, *PSMC5* NM_002805.6, *PSMD6* NM_014814.3, *PSMD11* NM_002815.4, *PSMD12* NM_002816.5, *CUL3* NM_003590.5, *CUL4B* NM_001079872.2, *BAP1* NM_004656.4 and *USP7* NM_003470.3 (GRCh38). Variant positions were mapped onto three-dimensional structures of the human 26S proteasome, CUL3, CUL4B, BAP1 and USP7. For structural mapping, *CUL4B* transcript positions were converted to residues of the UniProt canonical isoform (offset +18; for example, p.Arg370* maps to residue 388), while labels use transcript numbering.

Clinical features were extracted from clinician-provided tables and from the supplementary tables of the original publications and coded without clinical re-interpretation as present (explicit presence or text describing an abnormality), absent (explicit absence or “normal”) or not assessed (missing, not done or not reported). When several source fields mapped to one feature, present took precedence over absent and absent over not assessed. Prevalences were calculated on assessed-only denominators, and the 19S proteasome and UPS-enzyme groups were compared descriptively without inferential testing.

### T-lymphocyte expansion and sample preparation

Peripheral blood mononuclear cells (PBMCs) were isolated by density-gradient centrifugation from blood collected at clinical visits, frozen in fetal calf serum containing 10% DMSO and stored in liquid nitrogen. T lymphocytes were expanded from thawed PBMCs on irradiated allogeneic PBMC feeder cells in RPMI containing 8% human serum, phytohaemagglutinin and interleukin-2, and maintained for 14 days with adjustment of cell density. On day 14, cells were counted and divided for assays: 0.5–1 × 10⁶ cells frozen in RPMI with 20% fetal calf serum and 10% DMSO for ATAC-seq; 5–10 × 10⁶ cells frozen in PBS with 20% fetal calf serum and 10% DMSO for ChIP-seq; and 1 × 10⁶ cells in QIAzol for RNA and small-RNA sequencing. Samples were received in several batches; the first defined the discovery cohort and later batches the validation series.

### Chromatin profiling

ATAC-seq libraries were prepared with the Omni-ATAC protocol [58] from 50,000 viable cells: nuclei were isolated, transposed with Tn5, and transposed DNA was purified, amplified, purified again and size-controlled. For ChIP-seq, chromatin was digested with micrococcal nuclease to mononucleosomes and immunoprecipitated with antibodies against H3K27ac, H3K27me3 and H2AK119ub coupled to protein G magnetic beads; a fraction of digested, non-immunoprecipitated chromatin from each preparation series was kept as input. Libraries were prepared with the NEBNext Ultra II DNA Library Prep Kit for Illumina. Affected and unaffected samples were distributed across preparation series in a balanced manner (Fisher’s exact test). ATAC-seq and ChIP-seq libraries were sequenced paired-end with target depths of 50 × 10⁶ and 30 × 10⁶ reads per sample, respectively. The histone layer historically labelled H3K4me3 in the saved model files corresponds to H3K27me3, as confirmed by the investigators; all figures and analyses use H3K27me3.

ATAC-seq and ChIP-seq reads were processed with a common ENCODE-style pipeline: quality control with FastQC and MultiQC; adapter and quality trimming with Cutadapt (Nextera adapters for ATAC, TruSeq for ChIP); alignment to GRCh38 with Bowtie2 [59] (–very-sensitive, insert size 10–700 bp); duplicate removal with Picard MarkDuplicates; removal of improperly paired, mitochondrial and ENCODE blacklist fragments [60] with SAMtools and BEDTools; and quality assessment by fraction of reads in peaks and inter-sample Spearman correlation (deepTools). Peaks were called per sample with MACS2 [61] on paired fragments: narrow peaks without control for ATAC-seq; against the matched input for ChIP-seq, as narrow peaks for H3K27ac and broad domains for H3K27me3 and H2AK119ub. Consensus regions present in at least two samples were merged per layer, and reads were counted per region with BEDTools multicov.

### RNA and small-RNA sequencing

Total RNA including the small-RNA fraction was extracted with the miRNeasy Mini Kit (Qiagen); only extracts with an RNA integrity number (RIN) above 7 were sequenced. Each extract was split for 3′ RNA profiling and small-RNA sequencing. mRNA was profiled by 3′ sequencing RNA profiling with unique molecular identifiers (3′ SRP/DGE-seq) [62] at a target depth of 5 × 10⁶ reads per sample, and reads were demultiplexed, aligned to GRCh38 and counted once per UMI with the BiRD 3′ SRP pipeline (28,307 genes). Small-RNA libraries were prepared with the NEBNext Small RNA Library Prep Set for Illumina, size-selected at approximately 140 bp on agarose gels and sequenced at a target depth of 10 × 10⁶ reads. Small-RNA reads were assessed with FastQC and miRTrace [63], trimmed with Cutadapt (quality ≥ 20), restricted to 18–30-nt R1 reads, collapsed, mapped to GRCh38 with the miRDeep2 mapper and quantified with the miRDeep2 quantifier [64] against miRBase 22.1 [65]; counts of identical mature sequences arising from several precursors were summed (2,656 annotated mature miRNAs). Discovery, validation and iPSC-derived samples were all profiled with this 3′ UMI protocol; the validation and iPSC-derived libraries were prepared and sequenced in separate batches.

### Discovery matrices and multi-omics integration

Four discovery samples were excluded before integration (two carrier parents, one sample failing ChIP-seq quality control and one sample available only for RNA), leaving 32 individuals (14 affected, 18 unaffected) with all six layers. Genes and regions on the sex chromosomes were removed from the chromatin layers and, for consistency, from the RNA layer (1,273 genes and 3–5% of regions), because exploratory analysis showed that sex chromosomes dominated chromatin variance; sex-chromosome miRNAs were retained because they can act in trans. Genes and miRNAs with fewer than 10 reads in at least 10% of samples were removed, leaving 9,901 genes and 579 miRNAs; the consensus-peak rule served as the filter for chromatin layers. Each layer was normalised separately with the DESeq2 variance-stabilising transformation [66] without a design (blind = TRUE), and the 5,000 most variable features of the RNA, ATAC and each histone layer, together with all 579 miRNAs, were retained.

The six layers were integrated with MOFA2 [39] with one group, Gaussian likelihoods and eight factors, the maximum recommended for 32 samples. The built-in quality control flagged factors correlated with the number of detected features. Factor 6 was oriented to have higher scores in affected individuals.

Factor–status associations were tested with two-sided Mann–Whitney tests with Benjamini–Hochberg adjustment across the eight factors [67] and expressed as rank-biserial correlations. Selection-aware inference used the minimum P across the eight fitted factors under 20,000 unrestricted label permutations, with one added to numerator and denominator. For six families with an affected child and at least one profiled parent, affected scores were compared with the parental mean by an exact signed-rank test and in a family random-intercept model. Layer projections were computed by multiplying each layer’s centred data by its Factor 6 weights; projection AUC and model-explained variance were evaluated separately. The frozen RNA signatures comprised the 134 most negatively and 116 most positively weighted genes (95th percentile of absolute weight).

### Functional characterisation of Factor 6

Preranked GSEA was performed on the full RNA weight vector with MSigDB Hallmark, GO biological process and Reactome sets of 10–500 genes [68, 69], using gseapy with 10,000 permutations; sets with FDR < 0.05 were considered enriched. For comparison with conventional analyses, differential expression and differential H3K27ac were tested with DESeq2 (design ∼ status; BH-adjusted P < 0.05).

High-confidence protein interactions among signature genes (combined score ≥ 700) were obtained from STRING v12 [70], partitioned into modules with the Louvain algorithm [71] and annotated by GO enrichment. Chromatin regions were assigned to genes with rGREAT [72] (basal domain −5 kb to +1 kb, extension up to 1 Mb), and miRNA targets for the initial overlap analyses were taken from mirDIP [73] (very high confidence). Overlaps between signature genes and differential or factor-contributing features were tested with Fisher’s exact test using the 5,000 MOFA RNA genes as universe. Transcription factor motifs were assessed in ATAC-seq and ChIP-seq peaks with HOMER [74] using a combined vertebrate motif library, and transcription factor-associated activity was inferred from DoRothEA regulons of confidence A–C [75] with decoupleR [76]; factors supported by both approaches were considered convergent. Signature genes were compared with green genes of intellectual disability and epilepsy panels in PanelApp England and Australia [54].

Principal-component analysis of the discovery RNA view (32 individuals) used the 5,000 features of the MOFA input, or the 250 frozen signature genes, centred and scaled per gene and decomposed by singular value decomposition. Scores on the first component were compared between affected and unaffected individuals by a two-sided exact Wilcoxon rank-sum test. Because the 250 genes were selected through a status-associated factor, this comparison is descriptive and not an independent test (Supplementary Fig. S13).

### Validation series and fixed-signature testing

The validation series was processed per plate. Sixty-nine validation libraries were sequenced, of which 67 (28 affected and 39 unaffected individuals) passed to curation; the two libraries not carried forward were from affected participants already profiled in discovery. We then excluded four unaffected participants already profiled in discovery, one *CUL4B* participant whose RNA-inferred sex (*RPS4Y1* and *XIST* expression) did not match the recorded sex, and one adult *PSMC3* variant carrier without reported intellectual disability, flagged in the master table for separate consideration, leaving 26 affected and 35 unaffected individuals across two plates. All validation analyses, including co-expression preservation, used these 61 participants. Family identifiers were taken from the master table; two documented families had members in both cohorts, and five validation participants lacked family identifiers. Covariates (model M2) comprised log library size, the share of reads in the 50 most abundant genes and mean log-CPM of marker genes for CD4 and CD8 T cells, NK cells, B cells and monocytes (Factor 6 genes removed from marker lists), z-scored within plate.

The frozen F6− and F6+ sets were tested without modification. Preranked GSEA used the covariate-adjusted affected-versus-unaffected statistic (gseapy, 10,000 permutations). Individual ssGSEA scores [77, 78] were computed per plate on log-CPM of expressed genes, centred and scaled on unaffected participants of the same plate, and compared by a trimmed-mean difference with a label-permutation P value. Subsequent regressions expressed affected–unaffected differences in unaffected SD units with approximate 95% intervals from family-cluster standard errors with finite-sample correction and normal critical values. Stratified analyses examined previously and newly represented genes and the four UPS classes; fits were repeated after omitting each gene and each family cluster, after excluding the two largest affected strata, after excluding the two documented shared families and after restricting to provisional P/LP variants. Co-expression preservation is described in the next subsection. F6− functional components (glycolysis/biosynthesis, DNA replication/repair, mitosis/spindle, kinetochore/cohesion, effector/activation and unassigned genes) were defined in discovery from the STRING interaction modules and GO annotation of F6− genes, and their shifts were tested against label-permutation nulls.

### Co-expression preservation of F6−

For WGCNA module preservation, expression was variance-stabilised separately for discovery and for the pooled validation counts (DESeq2 blind variance-stabilising transformation [66]; genes with at least 10 reads in at least 4 samples, together with all Factor 6 RNA model genes) and residualised by ordinary least squares on clinical status in discovery (∼ Condition) and on validation plate and clinical status in validation (∼ cohort + Condition). No composition or technical covariates (model M2) were included, so correlations were computed after removal of the case–control mean shift and, in validation, the plate effect. Preservation was quantified with WGCNA::modulePreservation() [79, 80] (WGCNA 1.72-5, R 4.3.3) with discovery as the reference and validation as the test dataset. The analysis universe comprised the 4,992 Factor 6 RNA model genes present and variable in every dataset; each frozen set (F6−, 134 genes; F6+, 116 genes) was tested in a separate run, with the remaining model genes as background, using a signed network based on Pearson correlations (networkType = “signed”; the setting that reproduced the original density statistics), 200 permutations, random seed 12345, and maximum module and gold-module sizes of 1,000 genes. Zsummary is the mean of Zdensity and Zconnectivity; values above 10 indicate strong, 2–10 moderate and below 2 no evidence of preservation [80]. Comparing discovery with itself provided a positive control (Zsummary 10.0 for F6− and 8.5 for F6+). The original analysis, run on an earlier 65-participant validation list, was reconstructed with the same procedure from its documented inputs and settings and compared with the harmonised analysis (Supplementary Table S10).

The frozen F6− network was defined in discovery only: Pearson correlations of the residuals, signed adjacency ((1 + r)/2)^14, and the three strongest discovery partners of each gene, giving 324 frozen edges. Node area scales with cohort-specific intramodular connectivity (sum of signed adjacency to the other module genes) on a common scale set by the discovery maximum. The layout was computed in discovery with the Kamada–Kawai algorithm [81] on 1 − r and applied unchanged to validation, and the 11 labelled genes were chosen from discovery connectivity, network communities and functional categories without using validation data. For the network display and the NetRep-type statistics [82], expression was variance-stabilised with PyDESeq2 [83] and residualised as above; this Python implementation reproduced 42 NetRep statistics of the original analysis to within 0.0023. The statistics were cor.cor (correlation between discovery and validation gene–gene correlations across the module), the Spearman correlation of intramodular connectivity and the mean correlation over the frozen edges, compared with 10,000 random modules under four null models: gene-identity permutation, size-matched modules, modules matched for discovery mean expression, variance and connectivity (25 nearest neighbours), and modules additionally matched for discovery mean edge strength (±0.02; primary null, tuned on discovery data only). One-sided empirical P values were (1 + number of null values ≥ observed)/(1 + 10,000); the smallest attainable value, 1 × 10⁻⁴, is reported as P ≤ 1.0 × 10⁻⁴. Complementary statistics were adjusted by the Holm method, and the random seed was 20261215. A NetRep-type permutation of module genes in the test data was added post hoc and is not part of the primary inference. Sensitivity analyses used each validation plate separately, exclusion of participants from families shared with discovery and a family-level bootstrap (2,000 resamples). Python 3.13 with pydeseq2 0.7.0, numpy 2.5.3, pandas 3.0.5, scipy 1.18.1 and networkx 3.7 was used.

### Shared programmes, regulators and gene-specific readouts

Gene sets and gene-specific predictions were fixed in a configuration file before testing: Hallmark E2F targets, G2/M checkpoint, MYC targets V1, mTORC1 signalling, oxidative phosphorylation and glycolysis, and a curated DREAM target set (MSigDB 7.5.1); and, for gene-specific readouts, constitutive 26S subunits excluding the five mutated proteasome genes (predicted higher in proteasome variants), Hallmark IFN-α response (higher in proteasome variants), direct p53 targets (higher in *USP7*), NFE2L2 targets (higher in *CUL3*) and PRC2 targets (lower in *BAP1*). Because the IFN-α set was the top positive set in the discovery enrichment, discovery is not independent for that readout. For each group, an OLS model (score ∼ plate + M2 covariates + group indicator) was fitted on unaffected participants plus the group, with 95% t-intervals and P values from 5,000 within-plate permutations. Gene-specific readouts used all T-cell plates with plate as covariate. F6− module differences by UPS subgroup (Fig. 4C) were mean affected–unaffected differences in unaffected SD units, tested by 10,000 label permutations. Inferred transcription factor-associated activity was estimated with decoupleR univariate linear models on DoRothEA A–C regulons (≥ 10 expressed targets) and compared with each factor’s own mRNA.

For chromatin analyses (discovery only), per-gene signals were the mean of overlapping normalised peaks at promoters (TSS ± 1 kb) for ATAC and H3K27ac and over gene bodies ± 2 kb for H3K27me3 and H2AK119ub (Ensembl GRCh38). Programme shifts were the mean per-gene Welch t of the set minus the genome-wide mean, against 2,000 status permutations. RNA–H3K27ac coupling was the per-gene Spearman correlation across individuals, compared with random gene sets drawn from matched expression deciles (10,000 draws). A chromatin-only MOFA of ATAC and the three histone layers was fitted with the same settings as the full model.

### Cellular-state adjustment and common-support analyses

To assess the sensitivity of validation programme effects to cellular state, models were extended sequentially with technical factors, RNA-derived composition covariates and expression-derived cellular-state proxies (activation, proliferation-independent state and broader state indices) whose genes were disjoint from the tested programmes. A linear fitted-status score from the fully adjusted model defined observed covariate support: pooled overlap removed participants outside the range shared by both groups; within-plate overlap applied the same rule per plate; and the strictest restriction additionally required an opposite-status observation within 0.2 full-cohort score SD on the same plate (caliper 0.051). Outcome models were refitted in each subset with fixed score scaling, and approximate intervals used family-cluster standard errors. Leverage and leave-one-donor-out ranges are reported in Supplementary Table S4.

### Mature miRNA analyses

Mature miRNA counts were normalised with median-of-ratios size factors, as for the MOFA input; plain CPM normalisation was rejected because highly abundant lymphocyte miRNAs produced a compositional artefact. Each miRNA was modelled as status + plate + sex + sequencing depth with family-cluster-robust standard errors (22 discovery family clusters), with sensitivity analyses using free label permutation, a plate-only model, addition of RNA-derived composition covariates, leave-one-gene-out and leave-one-family-out refits. MYC/E2F-induced paralog clusters (12 mature species of miR-17∼92, miR-106a∼363 and miR-106b∼25) and MYC-repressed miRNAs [48] were compared with all other miRNAs by Mann–Whitney tests. Donor-level programme scores were mean constituent z-scores, modelled with plate, sex and small-RNA depth and then with added composition proxies. For miR-182 and *FOXO1*, *FOXO1* was expressed as log₂(CPM + 1) with unaffected-reference scaling, and technical factors, composition, status and an activation proxy were added sequentially.

miRNA targets were compiled from experimentally supported interactions in an archived miRTarBase release (strong evidence: reporter, western blot, qPCR or northern blot) [84], predicted targets from miRDB v6.0 (score > 80; MSigDB 7.5.1) [85] and conserved 3′ UTR seed matches (MSigDB legacy microRNA sets) [86], all restricted to genes expressed in T cells; consensus targets were supported by at least two resources [37, 87]. Target–miRNA coupling was the mean correlation between a miRNA and its targets across individuals, compared with 300 non-target sets matched on expression, variance and targetability. Sixty-five candidate miRNAs (FDR < 0.25, ≥ 50% effect retained in every leave-one-gene-out fit, ≥ 15 targets) were frozen before validation analyses, and target-programme shifts were evaluated in both cohorts against matched nulls. For each miRNA, the target-set statistic was the univariate linear-model score of its targets in the covariate-adjusted, family-robust gene t statistics (affected versus unaffected), expressed as a z-score against 300 non-target sets matched on expression, variance and targetability. This z-score was multiplied by −1 for miRNAs increased in discovery and by +1 for miRNAs decreased in discovery, with direction frozen from the discovery miRNA measurements, so that positive values indicate a target shift in the direction expected from the measured miRNA change (direction-concordant target shift). The same orientation was applied in validation, where miRNAs were not measured. Chromatin and miRNA support for F6− membership were compared by logistic regression and cross-validated ridge models; we report cross-validated AUC for F6− membership and cross-validated R² for the discovery and validation differential t statistics, as descriptive internal measures, and block-permutation P values for adding the miRNA block to the chromatin block. In neural datasets, where miRNAs were not measured, inferred target programmes and host-gene transcripts were compared by clone.

### Developmental atlas analyses

The BTS atlas (Zenodo record 14177002) [42] was used after excluding unannotated cells; one donor identifier combining two ages was split, giving 81 analysis labels for 80 biological donors. Frozen F6− and F6+ were scored per cell with UCell [47] on log-normalised expression; within-cell rank scoring limits dependence on study-specific normalisation but cannot remove study effects. Donor–stage–cell-type summaries (≥ 10 cells) were used for developmental trajectories. Cell-type contrasts were computed within donors among eligible first-trimester samples, with exact donor sign-flip tests and donor bootstrap intervals, using both broad atlas annotations and the source annotations of the first-trimester study [41]. For proliferation matching, cells were matched within sample on E2F and G2/M scores computed from genes excluding F6−. Competitive reference gene sets were matched to F6− genes on expression, detection, variability and proliferation association, and observed contrasts were compared with their null distribution with BH adjustment across programmes.

### iPSC lines, differentiation and neural-model transcriptomics

Genetically modified organism work was authorised by the French Ministry of Higher Education and Research. PSMC5 p.Arg325Trp, PSMC5 p.Pro320Arg and PSMD6 c.277A>T p.Lys93* were introduced into the ASE9211 iPSC line by nucleofection of guide RNA–Cas9 ribonucleoproteins with repair templates, followed by flow sorting and low-density clonal selection. Clones were genotyped by PCR and Sanger sequencing and screened for recurrent pluripotent stem cell karyotypic abnormalities (iCS-digital PSC). Heterozygous clones were compared with the parental line and with wild-type clones from the same editing campaign. iPSC lines from two hemizygous *CUL4B* patients (p.Arg370* and p.Leu846Alafs*13) were compared with gene-corrected derivatives. Trilineage differentiation used the StemMACS Trilineage Differentiation Kit (7 days; identity by SOX1 and PAX6 RT-qPCR). NPCs were derived over 28 days by dual-SMAD inhibition [44] with the STEMdiff SMADi Neural Induction Kit, with identity assessed by SOX2/nestin immunostaining and SOX1, PAX6 and nestin RT-qPCR. Unguided cerebral organoids were generated with the STEMdiff Cerebral Organoid Kit, based on Lancaster et al. [43], and several pieces per culture were sampled at day 40 and lysed whole. An iPSC sample was retained at the start of each differentiation series.

Neural-model 3′ RNA-seq technical replicates were summed per sample. The clone was the unit of analysis: tests compared clone means by exact permutation of clone labels (smallest attainable P: 0.029 for 4 vs 3 or 3 vs 4 clones, 0.10 for 2 vs 3, 0.005 for 6 vs 4). Gene-set scores were mean gene z-scores after filtering (mean log-CPM > 2) and within-batch centring. For organoids, total differences averaged clone means equally. For conditional differences, programme scores were regressed on assigned genotype and a proliferation score (Hallmark E2F and G2/M genes excluding F6−), a progenitor index (SOX2, PAX6, NES, HES5, FABP7, SOX1, VIM), a neuronal index (DCX, STMN2, MAP2, ELAVL4, INA, NEUROD6, TUBB3) and a non-neural index (TTR, CLIC6, COL1A1, COL3A1, DCN, LUM, PMEL, MITF, TYRP1) across organoid sub-samples, refitting the adjustment for every whole-clone assignment (35 for PSMC5, 10 for PSMD6); the covariate component was subtracted and adjusted values were averaged within clone. Two-sided P values compared absolute differences, including ties.

### NPC culture, reverse transcription and qPCR

NPCs from the ASE9211 background comprised heterozygous PSMC5 p.Arg325Trp clones G1, G8 and H1, the parental ASE9211 line and wild-type clones B10 and C10 from the R325W and P320R editing campaigns, respectively. Cells were plated at 0.75 × 10⁶ per well on Matrigel in 12-well plates and cultured in STEMdiff Neural Progenitor Medium (STEMCELL Technologies, 05833) or in N2B27 (1:1 DMEM/F12 and Neurobasal with N2, B27, GlutaMAX, HEPES, ascorbate, and 20 ng/mL each of bFGF and EGF), with medium changed every two days. RNA was collected in QIAzol at D0 and on days 3 and 6 in each medium and quantified by Qubit. Reverse transcription used ProtoScript II with random primers (5 min at 25 °C, 60 min at 42 °C, 5 min at 80 °C) from 1,000 ng RNA per sample except H1 D0 (500 ng). Each TaqMan reaction contained 2 µL cDNA (planned 10 ng/µL), 5 µL reaction mix, 0.5 µL probe, 0.2 µL ROX and 2.3 µL water, run on a QuantStudio 5 in two 384-well plates with duplicate wells per sample–assay and duplicate no-template controls per assay and plate. Targets were *TOP2A*, *DLGAP5*, *MAD2L2*, *CENPV*, *SEMA7A*, *GSTP1*, *MKI67*, *PAX6*, *SOX1* and *TUBB3*, with *HPRT1* and *RPL13A* as references.

Instrument sample and target names were reconciled with the final plate map, preserving well-level values and flags. For each assay, the two plate-specific automatic thresholds were averaged and Ct was linearly interpolated at the first upward crossing of the common threshold in the exported baseline-corrected ΔRn curve, requiring the next cycle to remain above threshold. Duplicate Cts were averaged, and −ΔCt was calculated as the mean of the same-sample *HPRT1* and *RPL13A* Cts minus the target Ct, so that higher values indicate higher expression and one unit corresponds approximately to a two-fold difference. Sensitivity analyses used instrument Ct, each reference alone, exclusion of duplicate pairs discordant by > 0.5 or > 1 Ct, exclusion of flagged wells, additive plate adjustment, leave-one-clone-out and leave-one-gene-out analyses, and exclusion of H1. Assay efficiencies were unavailable, so effects are reported in −ΔCt units. Genotype differences per condition were differences in clone means with Welch tests and pointwise 95% intervals, with BH adjustment across the 50 gene-by-condition tests and, separately, across ten programme tests. The four-gene mitotic and six-gene F6− scores were equal-weight means of component −ΔCt values. For trajectories, the control D0 mean was subtracted per target and each clone’s single D0 value was shared by both medium paths, so D0 was not counted as independent observations. Responses were within-clone changes from D0, and genotype interactions were differences in mean within-clone change, tested by Welch tests.

For comparison with RNA-seq, an earlier 3′ RNA-seq series of the same clone lines was linked to corrected metadata, technical libraries were summed per clone, and log₂ CPM differences between G1/G8/H1 and ASE9211/B10/C10 (matched) or ASE9211/B10/C10/E5 (full) were tested with exact clone-label permutation. Harvest and aliquot correspondence between the RNA-seq and qPCR series could not be verified.

### Flow cytometry of T cells

Flow cytometry was performed on T cells from one affected individual and the unaffected father in three experimental repetitions using cells from the same donor pair. Cells were analysed with or without three-day CD3/CD28 pre-activation for CD69, CD25, Ki-67, Caspase-3 and a viability dye. For intracellular cytokines (IFN-γ, TNF-α, IL-2 and others), cells received a common four-hour PMA/ionomycin restimulation with brefeldin A. Gated frequencies were summarised per condition and repetition in GraphPad Prism 10; dye-negative frequencies combined the corresponding Caspase-3 quadrants. Correspondence between experimental runs across conditions is provisional, so repetitions are displayed without linking.

### Statistics and software

Unless stated otherwise, tests were two-sided, P values are nominal, and FDR or BH-adjusted values are reported where multiple tests formed a family. Approximate intervals from family-cluster models use normal critical values. Effect sizes are expressed in unaffected-participant SD units (T-cell programme scores), UCell units (atlas), −ΔCt units (qPCR) or log₂ CPM differences (RNA-seq). Analyses used R (DESeq2, MOFA2, GSVA, singscore [88], fgsea [89], WGCNA 1.72-5, STRINGdb, rGREAT, UCell, effectsize [90]) and Python 3.13 (numpy 2.5.3, pandas 3.0.5, scipy 1.18.1, gseapy 1.3.2, decoupler 2.3.1, matplotlib 3.11.2, pydeseq2 0.7.0, networkx 3.7). Organoid and NPC differential analyses in the exploratory stage used limma–voom with clone blocking [91].

## Data availability

Normal developmental reference data are available from the BTS atlas (Zenodo record 14177002). Earlier PSMC5 3′ RNA profiling and BAP1 ChIP-seq studies deposited data in GEO under accessions GSE288665 and GSE190394, respectively [18, 25]; some of the samples analysed here may be included in those data sets. Processed molecular matrices, the fitted integration model and the targeted experimental measurements generated in this study are held in institutional storage. Raw sequencing data will be deposited in a controlled-access repository compatible with participant consent, and aggregate source data for all figures will be released with the published article, subject to institutional and consent approval.

## Code availability

Analysis and figure-generation code will be released in a version-controlled repository with an archived identifier upon publication.

## Acknowledgements

We thank the participants and their families, and the referring clinicians. For this work, S.K. and J.P. were awarded research grants from the Agence Nationale de la Recherche (ANR) for the project ANR-21-CE17-0005 (UPS-NDDecipher) and as a partner of the European Joint Programme on Rare Diseases (EJP RD) for the project ANR-22-RAR4-0001-01 (UPS-NDDiag), from la Région des Pays de la Loire as part of the National Trajectory program for the project TN_2021_AAP_UPS-NDDECIPHER_INSERM_154550, and from Nantes University Hospital (AOI 2021; grant RC22_0020) for the BioTND-UPS biobank. The EJP RD initiative received funding from the European Union’s Horizon 2020 research and innovation program under grant agreement N°825575. J.P. and S.K. received funding from the Mutuelles AXA through the TND-UPS project, led by S.B., S.K., and F.E. and funded for 3 years through the patronage of the Mutuelles AXA as part of its health program dedicated to supporting innovative research projects in France. KO is supported by the Estonian Research Council grant PRG2040.

