## Supplementary information for "Multi-omics integration uncovers convergent gene-regulatory alterations across ubiquitin–proteasome system-associated neurodevelopmental disorders"

**Supplementary Figures S1–S14** (this document)

**Supplementary Tables** (separate workbook, UPS_NDD_Supplementary_Tables.xlsx):

Table S1. Variants, CADD scores and provisional ACMG/AMP classification (individual-level; not included in the public workbook, to protect participant confidentiality)
Table S2. Phenotype prevalence by feature and molecular group
Table S3. Genetic-breadth and omission estimates for F6− and E2F targets
Table S4. Cellular-state adjustment and common-support models
Table S5. Donor-level mature miRNA programme models and miR-182–FOXO1 coupling
Table S6. Organoid clone-level total and conditional module estimates
Table S7. NPC qPCR genotype effects and leave-one-clone-out estimates
Table S8. BTS atlas source-annotation paired tests and matched reference gene-set tests
Table S9. Inferred transcription factor-associated activity and mRNA in discovery and validation
Table S10. Co-expression preservation of F6− and F6+: WGCNA module preservation (harmonised and earlier validation lists) and NetRep-type statistics

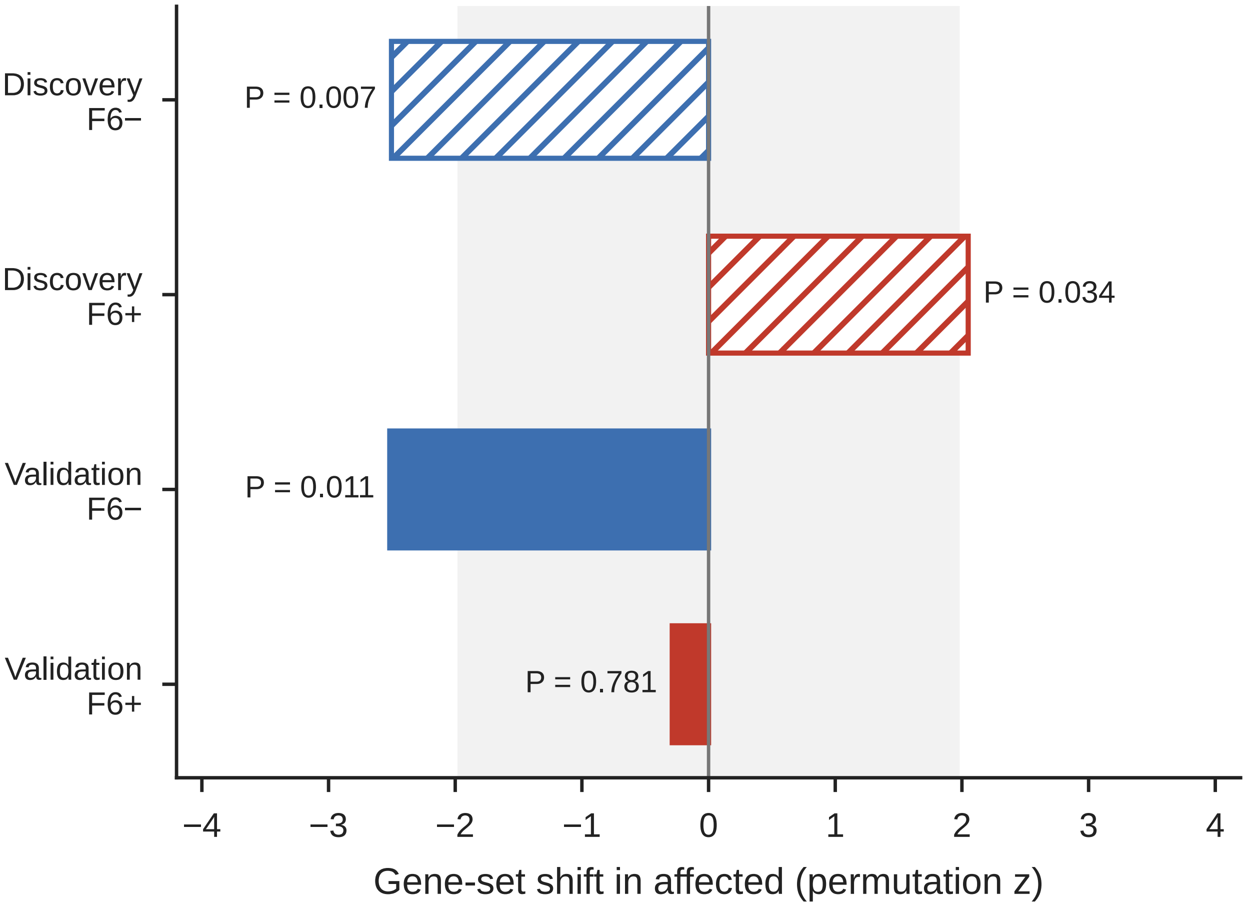


**Supplementary Figure S1. Validation gene-set shift of the frozen signatures.** Observed shift of F6− and F6+ gene-set statistics in the validation series relative to the label-permutation null (z), after covariate adjustment; this repeats the gene-set test behind Fig. 3B with a permutation-based statistic.

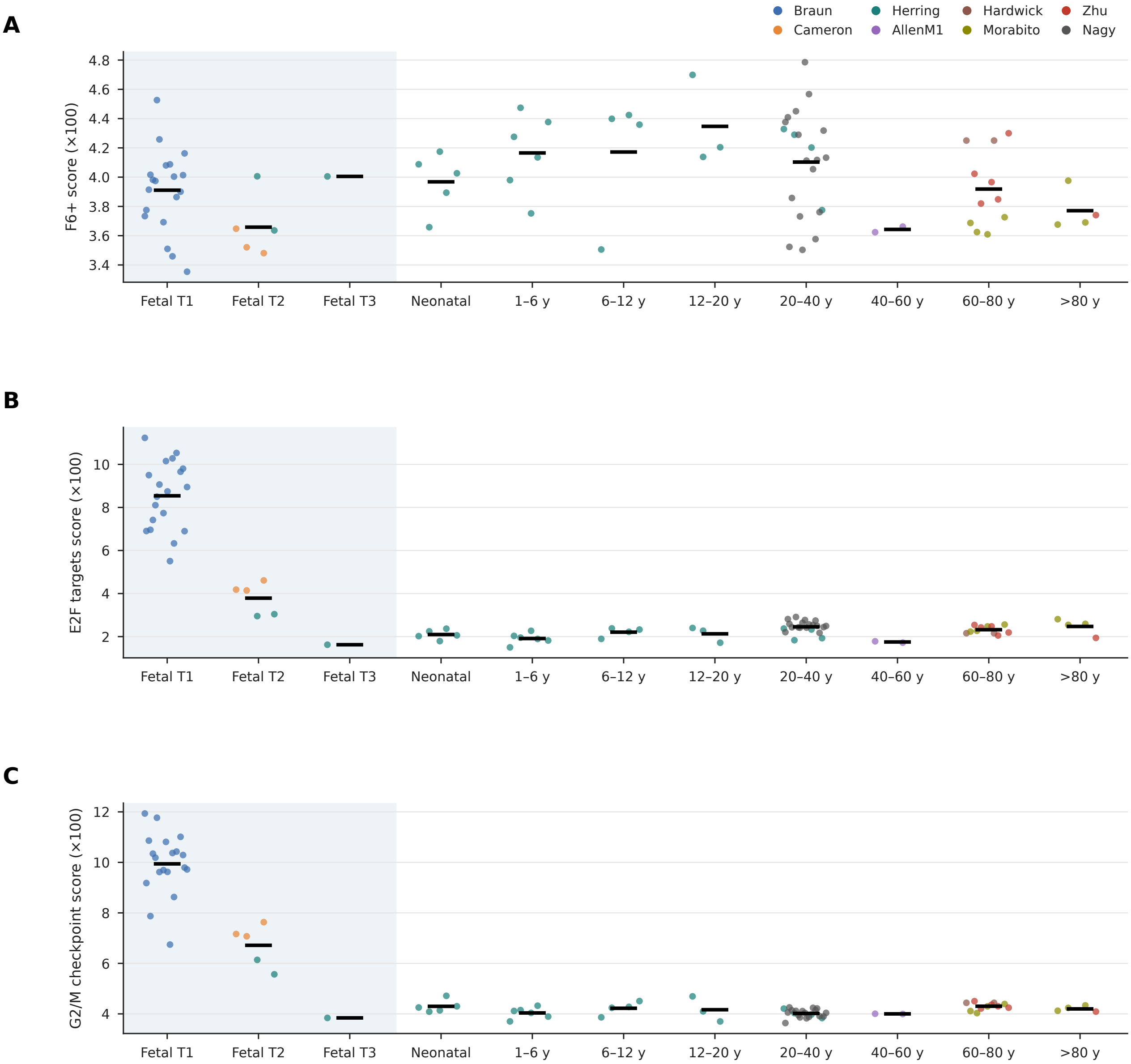


**Supplementary Figure S2. Developmental trajectories of frozen signatures in the BTS atlas.** Donor–stage UCell scores for F6−, F6+ and component programmes across 11 developmental strata of the normal human brain (393,060 cells; 80 biological donors; eight studies). Points, donor means; colours, source study. First-trimester cells derive from one study, so stage and study are partly confounded.

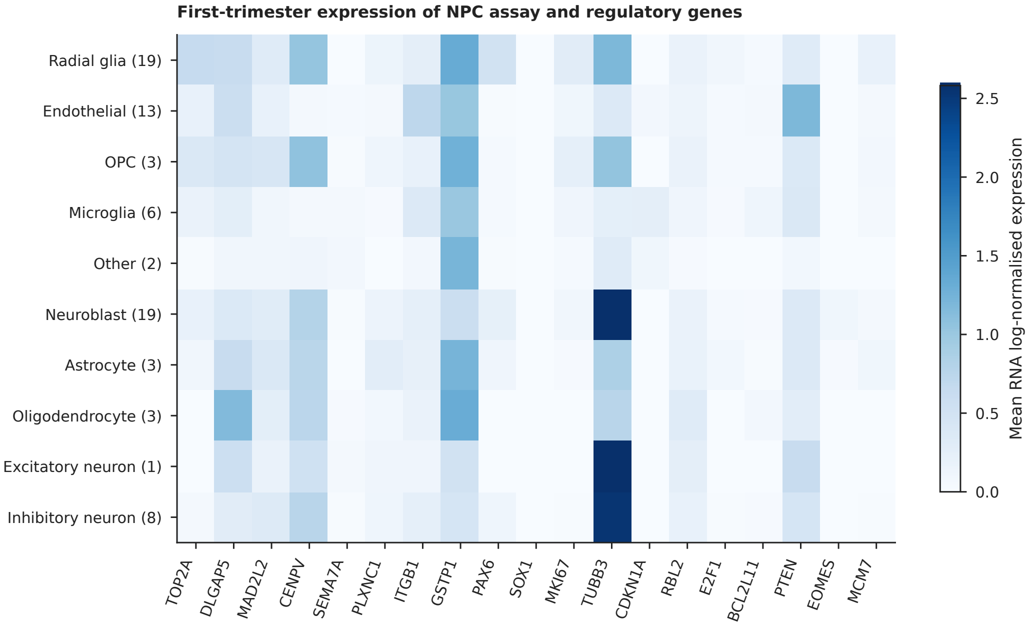


**Supplementary Figure S3. Expression of signature genes across first-trimester cell types.** Mean expression of F6– genes by broad atlas cell type in the first trimester, grouped by functional module. Values are descriptive; donor-level contrasts are in Fig. 5B,C and Supplementary Table S8.

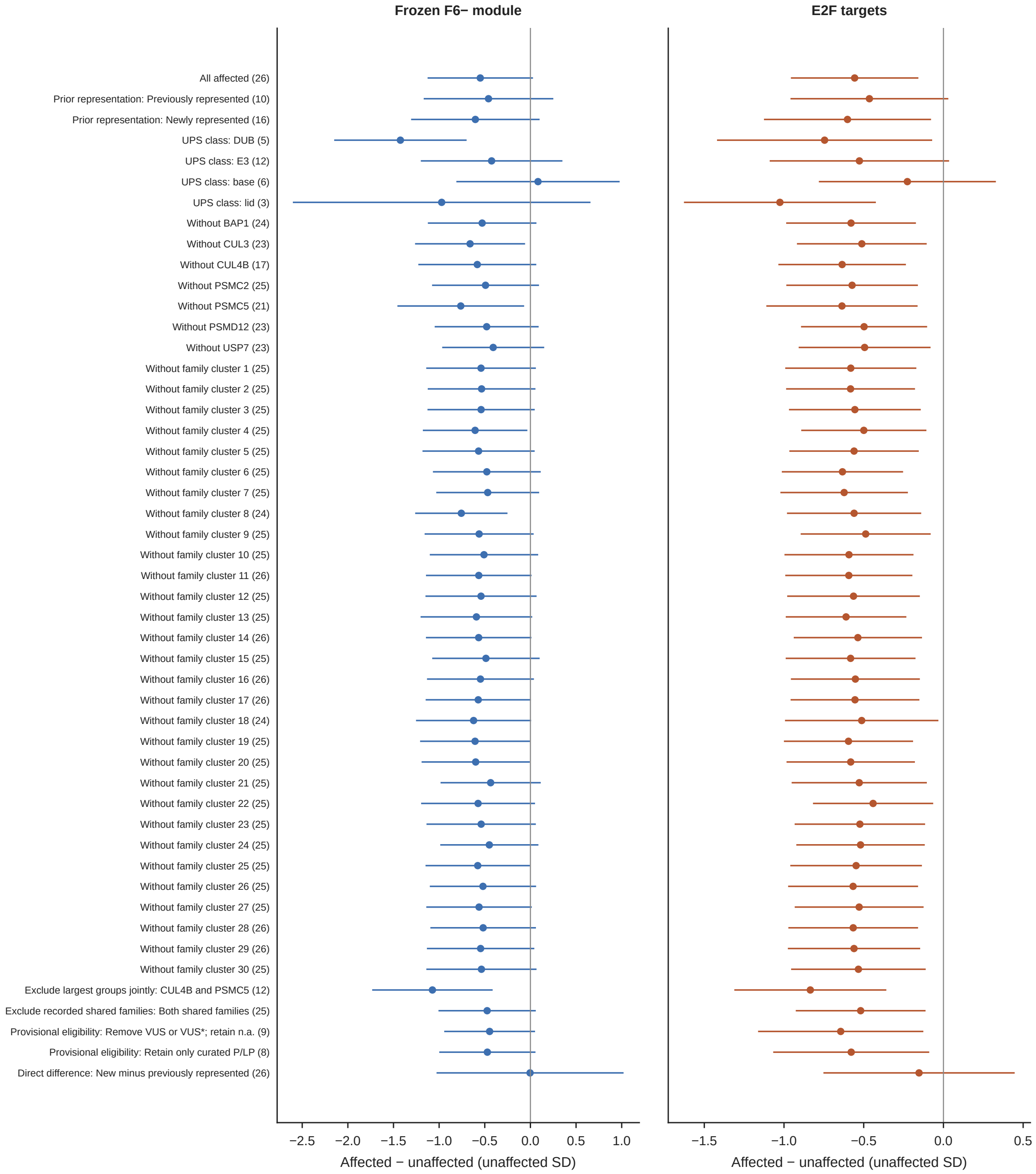


**Supplementary Figure S4. Complete genetic-robustness analyses of the validation endpoints.** Affected–unaffected differences (unaffected SD units; approximate 95% family-cluster intervals) for the frozen F6− module and Hallmark E2F targets: overall, by prior representation and UPS class, leave-one-gene-out, leave-one-family-cluster-out, exclusion of CUL4B and PSMC5 together, exclusion of the two families with members in both cohorts, provisional eligibility restrictions and the direct new-minus-previously-represented difference. Numbers in parentheses, affected participants compared with 35 (or 34) unaffected participants. Source: Supplementary Table S3.

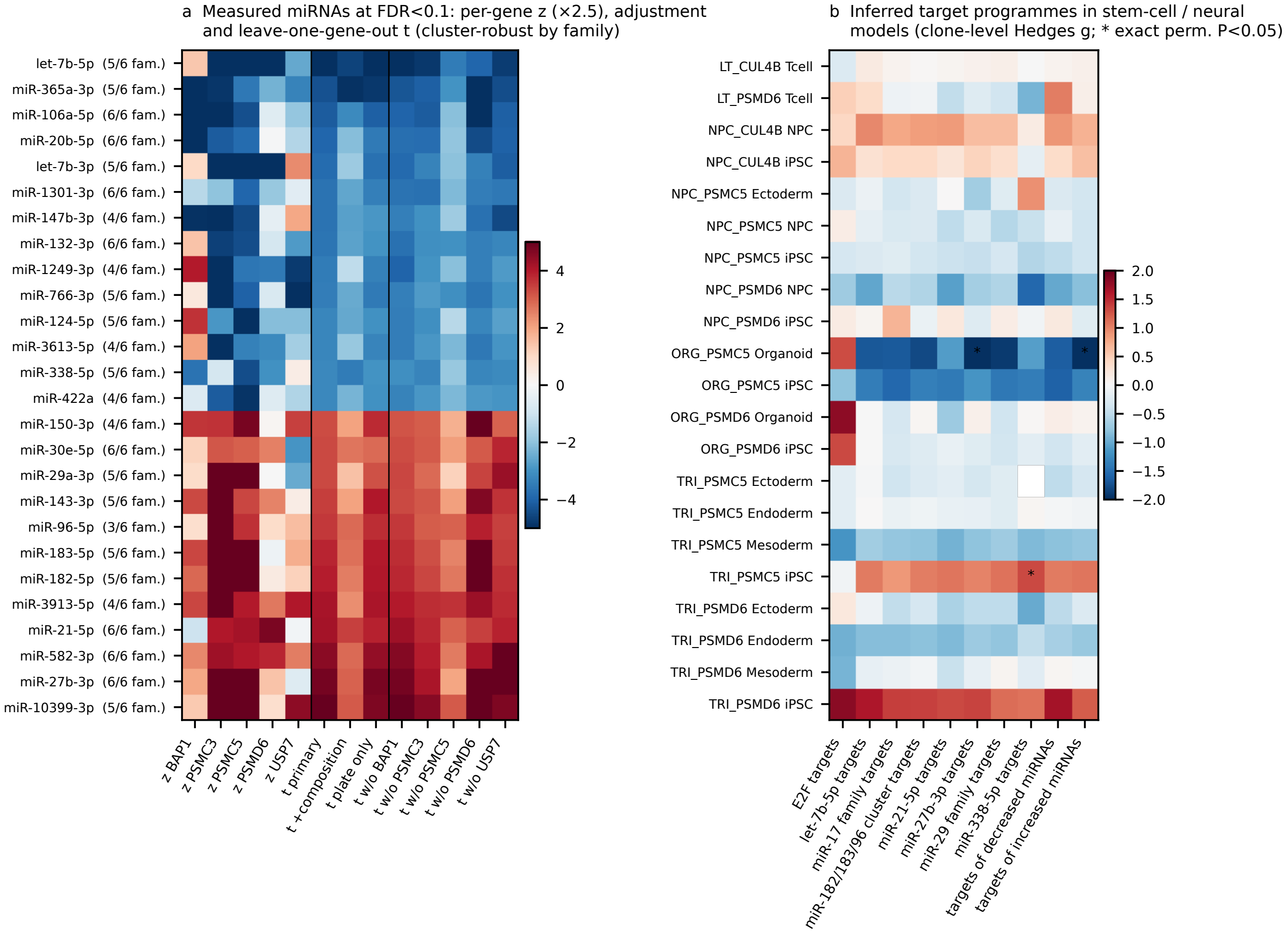


**Supplementary Figure S5. Robustness of mature miRNA differences and neural target programmes.** Left, leave-one-gene-out and leave-one-family-out robustness of differential mature miRNAs in discovery (sign retention and effect retained). Right, inferred miRNA target programmes across iPSC-derived contexts; mature miRNAs were not measured in these models.

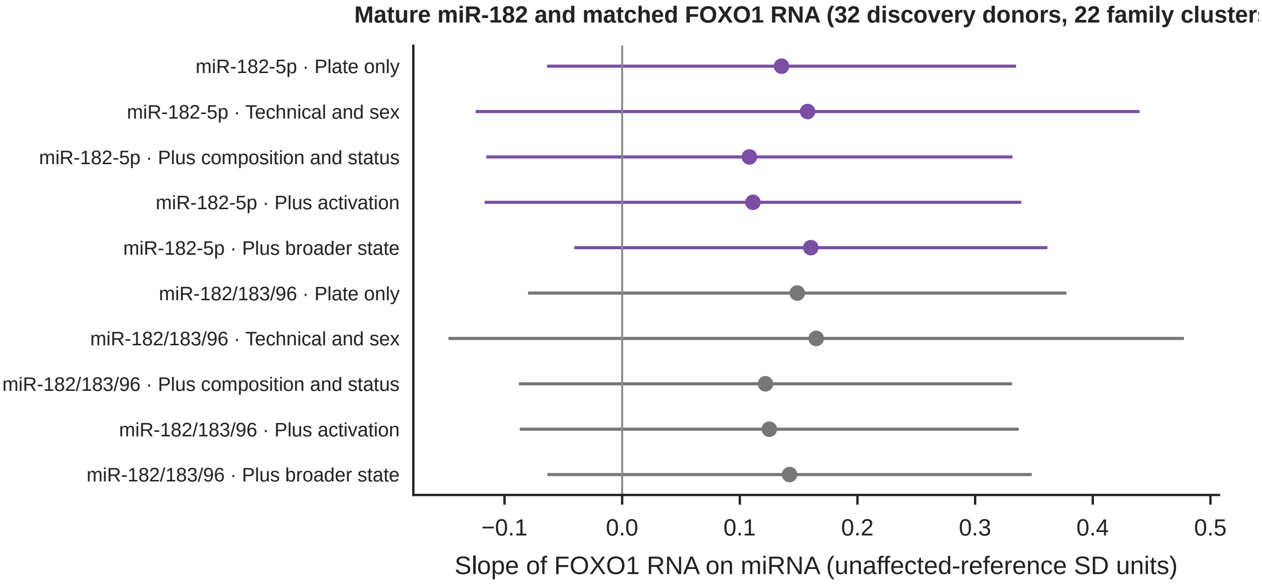


**Supplementary Figure S6. Mature miR-182 and matched FOXO1 RNA.** Slopes of FOXO1 RNA (log2 CPM + 1, unaffected-reference scaling) on miR-182-5p and on the miR-182/183/96 summary in 32 discovery donors, with sequential adjustment for plate, technical factors and sex, composition and status, an activation proxy and broader state proxies; bars, approximate 95% family-cluster intervals. The activation-adjusted miR-182-5p slope was +0.11 (−0.12 to +0.34). Steady-state RNA does not measure FOXO1 protein.

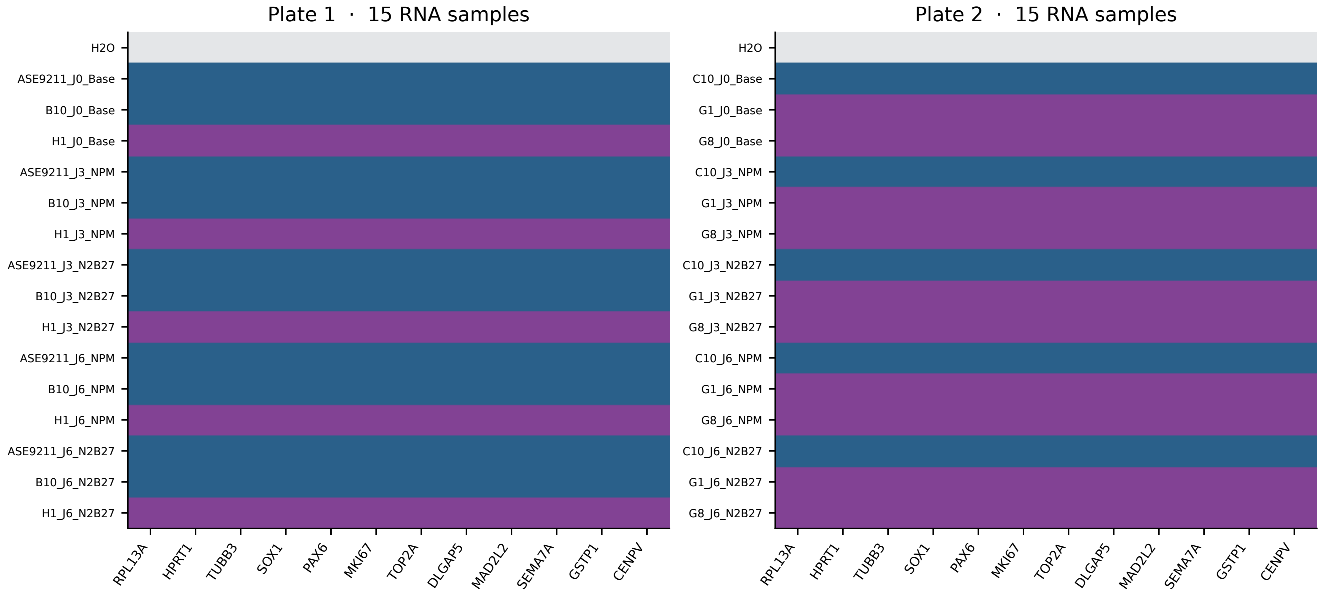


**Supplementary Figure S7. PSMC5 R325W NPC RT-qPCR: qPCR plate occupancy and well mapping.** Independent reanalysis of the two QuantStudio 5 exports (three R325W and three control clones; D0 and days 3 and 6 in NPM or N2B27). Effects are in $-\Delta Ct$ units relative to the mean of HPRT1 and RPL13A unless stated; assay efficiencies were unavailable.

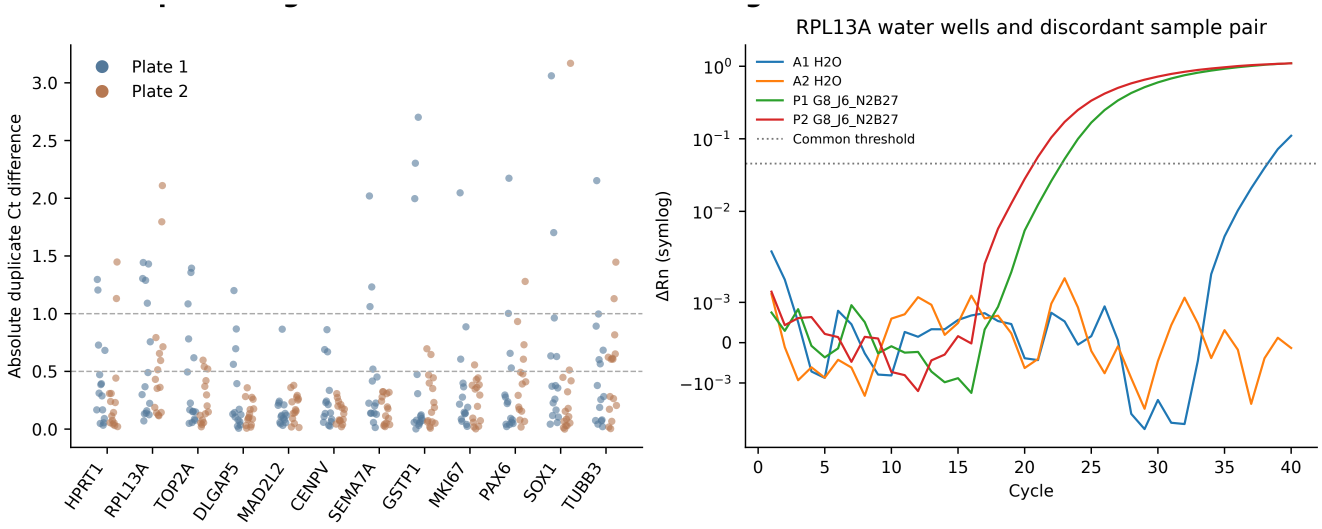


**Supplementary Figure S8. PSMC5 R325W NPC RT-qPCR: Duplicate agreement and no-template control diagnostics.** Independent reanalysis of the two QuantStudio 5 exports (three R325W and three control clones; D0 and days 3 and 6 in NPM or N2B27). Effects are in $-\Delta$Ct units relative to the mean of HPRT1 and RPL13A unless stated; assay efficiencies were unavailable.

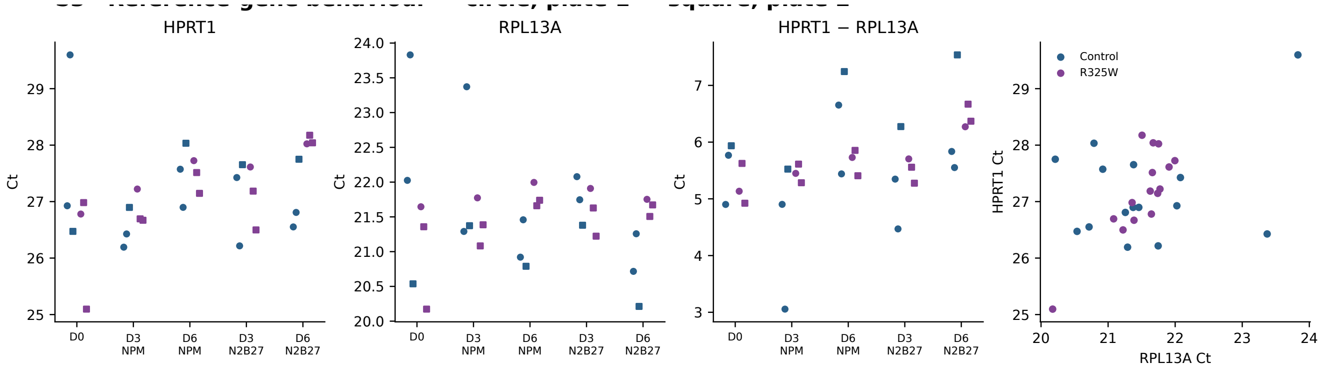


**Supplementary Figure S9. PSMC5 R325W NPC RT-qPCR: Reference-gene behaviour (HPRT1, RPL13A) by plate and condition.** Independent reanalysis of the two QuantStudio 5 exports (three R325W and three control clones; D0 and days 3 and 6 in NPM or N2B27). Effects are in $-\Delta Ct$ units relative to the mean of HPRT1 and RPL13A unless stated; assay efficiencies were unavailable.

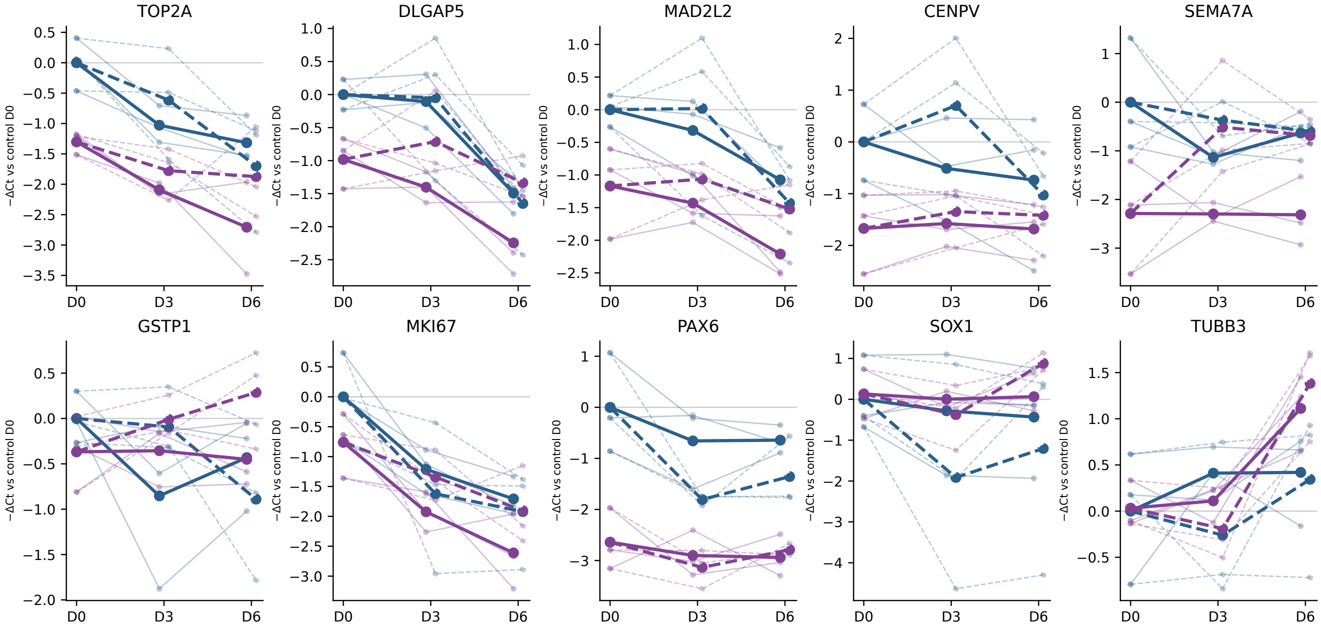


**Supplementary Figure S10. PSMC5 R325W NPC RT-qPCR: Individual target trajectories by clone and condition.** Independent reanalysis of the two QuantStudio 5 exports (three R325W and three control clones; D0 and days 3 and 6 in NPM or N2B27). Effects are in −ΔCt units relative to the mean of HPRT1 and RPL13A unless stated; assay efficiencies were unavailable.

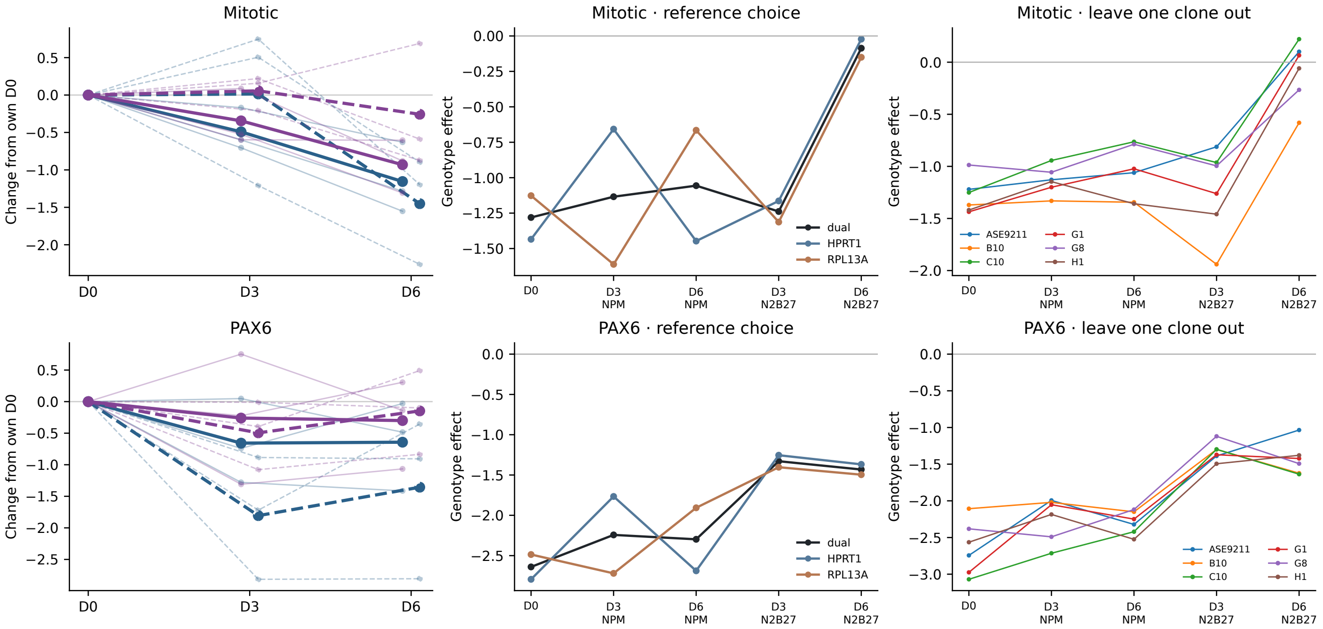



**Supplementary Figure S11. PSMC5 R325W NPC RT-qPCR: Baseline-normalised trajectories, reference choice and leave-one-clone-out sensitivity for the mitotic score and PAX6.** Independent reanalysis of the two QuantStudio 5 exports (three R325W and three control clones; D0 and days 3 and 6 in NPM or N2B27). Effects are in $-\Delta Ct$ units relative to the mean of HPRT1 and RPL13A unless stated; assay efficiencies were unavailable.

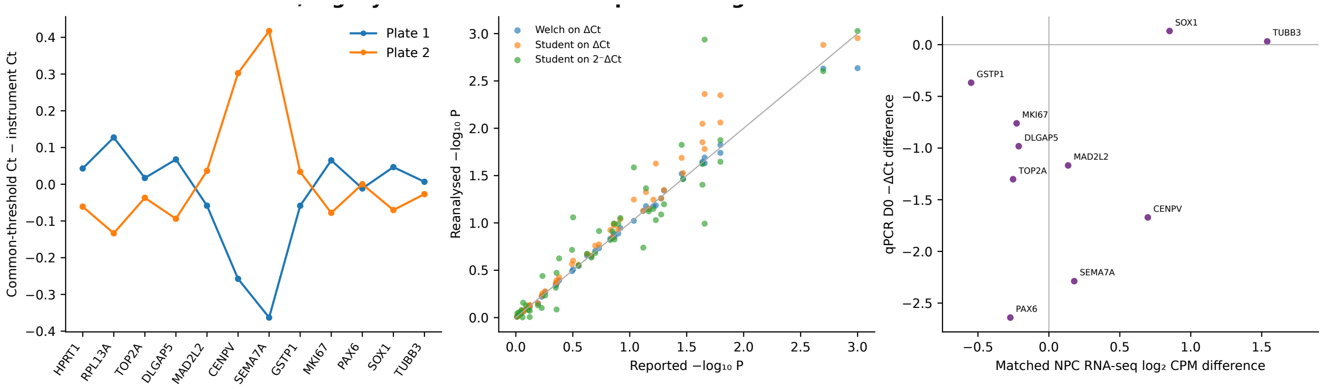


**Supplementary Figure S12. PSMC5 R325W NPC RT-qPCR: Threshold effects, comparison with the originally reported statistics and cross-platform agreement with NPC RNA-seq.** Independent reanalysis of the two QuantStudio 5 exports (three R325W and three control clones; D0 and days 3 and 6 in NPM or N2B27). Effects are in −ΔCt units relative to the mean of HPRT1 and RPL13A unless stated; assay efficiencies were unavailable.

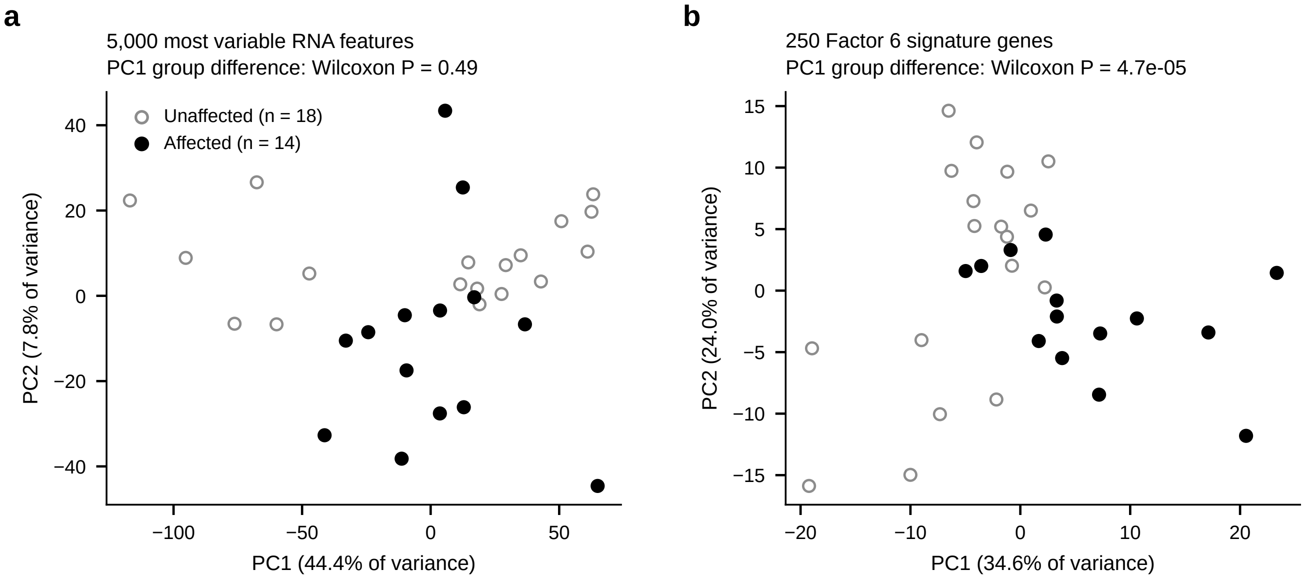


**Supplementary Figure S13. Principal-component analysis of the discovery RNA view.** Discovery T-cell RNA (14 affected, black filled circles; 18 unaffected, grey open circles). (a) First two principal components of the 5,000 RNA features used for MOFA (variance explained: PC1 44.4%, PC2 7.8%); PC1 did not separate the groups (two-sided exact Wilcoxon rank-sum $P = 0.49$). (b) The 250 frozen Factor 6 signature genes (134 F6−, 116 F6+; PC1 34.6%, PC2 24.0%); PC1 separated the groups ($P = 4.7 \times 10^{-5}$; Welch t-test $P = 3.2 \times 10^{-4}$). Features were centred and scaled; components were obtained by singular value decomposition. Because the 250 genes were selected through a status-associated factor, panel b characterises the discovery cohort and is not an independent test. Summary statistics: PCA_statistics.tsv.

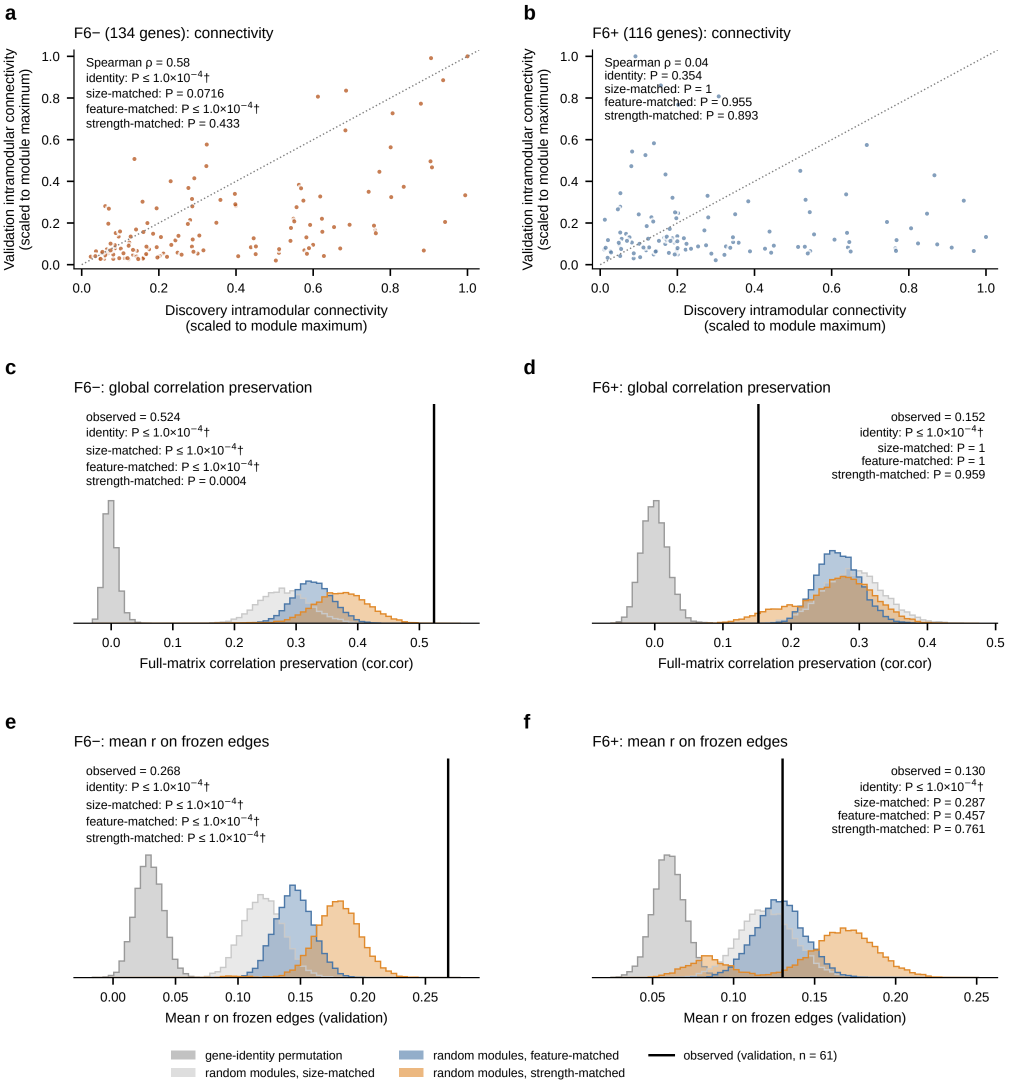


Frozen discovery network: each gene linked to its 3 most correlated module partners (discovery, n = 32). Validation: n = 61 (26 affected, 35 unaffected; expression re-normalised and covariate-residualised on these 61). Null models, 10,000 draws each: identity = rows and columns of the validation matrix permuted together; random modules = 134 (F6−) or 116 (F6+) genes drawn from the shared universe, discovery 3-nearest-partner network rebuilt and frozen per module, same edges evaluated in validation; feature-matched = nearest neighbours in discovery abundance, variance and connectivity; strength-matched = additionally matched on mean discovery edge r (±0.02, tuned on discovery only). $P = (1 + n{\geq}obs)/(1 + 10,000)$, one-sided. † No permutation reached the observed value: the smallest attainable empirical P is $1/10,001 = 1.0×10^{-4}$, so these values are upper bounds, not $P < 10^{-4}$. Edges and genes are not independent replicates; inference rests on the module-level nulls.

**Supplementary Figure S14. Preservation statistics for the F6− and F6+ co-expression networks in validation.** Validation: 61 harmonised participants (26 affected, 35 unaffected), with expression re-normalised and covariate-residualised on these participants. (a, b) Intramodular connectivity (scaled to the module maximum) in discovery versus validation for F6− (a, 134 genes) and F6+ (b, 116 genes), with Spearman ρ and one-sided empirical P values against four null models. (c, d) Global correlation preservation (cor.cor) of F6− (c) and F6+ (d) against 10,000 draws from each null model. (e, f) Mean Pearson r over the frozen discovery edges in validation for F6− (e) and F6+ (f). Null models: gene-identity permutation; random modules of the same size (size-matched); additionally matched in discovery for expression, variance and connectivity (feature-matched); additionally matched for mean discovery edge strength (±0.02; strength-matched, primary, tuned on discovery data only). $P = (1 + n{\geq}obs)/(1 + 10,000)$; †, no permutation reached the observed value, so $P \leq 1.0 × 10^{-4}$ is an upper bound (smallest attainable value $1 × 10^{-4}$). Genes and edges are not independent replicates; inference rests on the module-level null distributions. Sensitivity on the earlier 65-participant list: cor.cor 0.486 (strength-matched P = 0.001); plate 1 only 0.488, plate 2 only 0.387; without participants from families shared with discovery (n = 62) 0.496; unaffected participants only (n = 37) 0.413; family bootstrap (2,000 resamples, 32 families) 95% interval 0.33–0.49; F6+ 0.147 (strength-matched P = 0.96). Statistics were computed with a Python implementation that reproduced the original NetRep statistics to within 0.0023. WGCNA module preservation (Zsummary) of F6− and F6+ in the same 61 participants is shown in Fig. 3D, and its comparison with the earlier 65-participant analysis is given in Supplementary Table S10. Source: Supplementary Table S10.
